# Serum immune profiles across nutritional states in girls and young women with anorexia nervosa

**DOI:** 10.64898/2026.11.27.26369144

**Authors:** Marie-Louis Wronski, Friederike I. Tam, Ben Wielockx, Deepika Watts, Klaas Bahnsen, Michaela Ohme, Luca Sforzini, Giulia Lombardo, Claudia Förster Ribet, Sophie Wagner, Francesca Bartoli-Leonard, Courtney Worrell, Katrin Gramatke, Paul Ruser, Min Ae Lee-Kirsch, Veit Roessner, Carmine M. Pariante, Stefan Ehrlich

## Abstract

**Background:** Immune alterations may contribute to anorexia nervosa (AN), but findings are heterogeneous, and longitudinal evidence remains limited. Using a broad multiplex panel, we assessed cytokines and other immune markers across different stages of AN, and contextualized altered markers using a reference protein-association network.

**Methods:** In this cohort study, serum concentrations of 39 immune markers were measured in a large, rigorously phenotyped sample of female individuals aged 12.2-29.8 years: 108 acutely underweight patients with AN (AN-TP1), 82 reassessed after three months of successful weight-restoration (AN-TP2), 84 long-term recovered individuals (RecAN), and 108 healthy control participants (HC). Main analyses used age-adjusted linear mixed-effects models. Sensitivity analyses additionally adjusted for smoking, clinical comorbidities, medication use, contraception, and physical activity, and were complemented by Bayesian models. Protein-protein interaction network visualization contextualized effects using reference associations.

**Results:** Relative to HC, AN-TP1 showed higher eotaxin, interleukin-8 (IL8), and IL15 concentrations (Cohen’s d-range 0.53-1.22), supported by both sensitivity analyses, whereas eleven immune markers were lower, including C-reactive protein (CRP), interferon-gamma (IFNγ), IL7, IL12/IL23p40, IL16, and IL17A (d-range 0.36-1.46). During short-term weight-restoration, eotaxin, IL8, and two angiogenesis-related markers decreased (d-range 0.27-0.66), while 14 markers increased, notably CRP, IFNγ, IL7, IL12/IL23p40, IL16, and IL17A (d-range 0.28-1.20). Several marker differences were attenuated after short-term weight-restoration. In the independently recruited RecAN group, only MCP4 differed significantly from HC.

**Conclusions:** AN is associated with a state-dependent immunomodulatory profile rather than generalized inflammation. Differential, bidirectional immune alterations are partly attenuated during short-term weight-restoration. Altered markers map onto an interconnected inflammatory-immunomodulatory network.

## Introduction

Anorexia nervosa (AN) is an eating disorder (ED) that primarily affects girls and young women and is characterized by restriction of energy intake, low body weight, fear of weight gain, and disturbances in body image^1^. Despite advances in clinical and biological research, AN pathophysiology remains incompletely understood^2^. Current models implicate interacting psychological, metabolic, neural, and systemic biological processes, but robust mechanistic biomarkers remain lacking^3^. Improved insight into pathomechanisms is clinically important given the substantial psychiatric and somatic comorbidity, protracted course, and elevated mortality of the disorder^4,5^.

One biological system of growing interest in AN is the immune system^6^. Immune markers span inflammatory and immunoregulatory cytokines, acute-phase proteins, endothelial adhesion molecules, and angiogenesis-related growth factors and receptors, several of which also intersect with appetite, food intake, and other aspects of metabolism^7,8^. Circulating immune markers can signal to the central nervous system, including hypothalamic pathways involved in feeding regulation^9,10^. Immune marker alterations could be relevant to AN either as state markers reflecting the acutely underweight phase, or as enduring trait-related mechanisms indexing vulnerability, persistence, or relapse risk^11,12^. This framework is supported by epidemiological evidence suggesting a bidirectional relationship between EDs and autoimmune disease^13,14^.

The literature on immune marker alterations in AN has evolved from an early emphasis on a broad pro-inflammatory profile toward a more selective and heterogeneous model. Previous research indicated elevated interleukin-6 (IL6), tumor necrosis factor-alpha (TNFα), and IL1β in acute AN^7,15^; and elevated TNFα and IL1β across EDs^16^. The most comprehensive updated meta-analysis in AN, synthesizing 43 studies, reported a more differential pattern: IL6 and IL15 were elevated, and IL7 was reduced, whereas TNFα, IL1β, IL4, IL8, IL10, interferon-gamma (IFNγ), and monocyte chemoattractant protein (MCP) were not robustly altered^6^. These findings argue against a uniform systemic inflammatory state and instead suggest a complex immune dysregulation in AN.

Longitudinally, two individual studies found that IL6 and other inflammatory mediators (IL1β, IL8, and TNFα) decreased in patients with AN following three to six months of nutritional rehabilitation^17,18^. Nevertheless, the most recent meta-analysis provided only tentative evidence that IL6 may decrease during weight-restoration, whereas TNFα and IL1β did not change reliably; notably, the IL6 finding weakened after adjustment for publication bias^6^.

Mixed findings likely reflect both biological complexity and methodological variability in existing immune marker research on AN. Immune marker concentrations in AN can vary with age, illness duration, severity of undernutrition, psychiatric or somatic comorbidity, and medication use^6,12^. Consistent with this, the aforementioned meta-analysis reported substantial heterogeneity across most immune markers and a tendency for newer, higher-quality studies to yield smaller effect sizes^6^. Moreover, the field remains limited by the narrow range of immune markers examined, small and heterogeneous samples, inconsistent control of fasting and circadian factors, and comparatively little longitudinal work spanning acute illness, early weight-restoration, and sustained recovery^6^. Larger, well-phenotyped studies with rigorous covariate control and longitudinal assessment across illness stages are therefore needed to distinguish starvation-related state effects from more stable trait-related immune alterations and to identify which immune markers track recovery in AN.

The present study used multiplex profiling to comprehensively examine peripheral concentrations of immune markers in girls and young women across acute AN, short-term weight-restoration, and long-term recovery. For the cross-sectional comparison of acute AN and healthy individuals, we expected a pattern largely consistent with recent meta-analytic evidence^6,15^, namely higher IL6 and IL15 and lower IL7 concentrations, while also testing whether the broad multiplex panel would identify additional immune marker alterations. Given the limited evidence in individuals long-term recovered from AN, we examined whether immune markers normalize with sustained recovery or whether some alterations persist beyond the acute phase, suggesting possible trait-related biology. We also assessed a comparatively large longitudinal AN sample before and after approximately three months of successful weight-restoration, thereby extending limited evidence on the short-term reversibility of immune marker alterations. We hypothesized that longitudinal changes would differ across markers, with at least some showing partial normalization during short-term weight-restoration. More broadly, we used a reference protein-association network to contextualize marker alterations. In addition, we examined associations between marker alterations and clinical variables in acute and short-term weight-restored AN, and individuals long-term recovered from AN, including indices of nutritional state (body mass index [BMI] and leptin), duration of illness (DOI) or recovery (DOR), ED-specific symptoms, and depressive symptoms.

## Methods

### Study design and participants

This observational study was approved by the Institutional Review Board of TU Dresden and conducted in accordance with the Declaration of Helsinki. Data were obtained from the ongoing Saxon Anorexia Nervosa Study (SANS), with partial sample overlap with previous publications^19^. All participants, and legal guardians when participants were underage, provided written informed consent or assent.

The analysis sample comprised 300 girls and young women: (i) 108 acutely underweight patients with AN at baseline (time point 1, AN-TP1, aged 12.2-29.2 years), of whom 82 were reassessed after a mean of 84 days (≈3 months) of inpatient weight-restoration (time point 2, AN-TP2), with a BMI increase >12% (observed minimum in our sample: 14%; mean: 28%); (ii) 84 long-term weight-recovered individuals with a history of AN (RecAN, aged 14.0-29.8 years), and (iii) 108 healthy controls (HC, aged 12.4-28.7 years). TP2 assessments were unavailable for 26 patients for reasons including withdrawal of consent, loss to follow-up, and early discharge. All participants identified as White. AN was diagnosed using the Structured Interview for Anorexia and Bulimia Nervosa expert-rated version (SIAB-EX) adapted to meet DSM-5 criteria; study inclusion required BMI <10^th^ age percentile for participants aged <18 years or <18.5 kg/m² for participants aged ≥18 years^20^. Patients with AN were assessed within 96 hours of admission to intensive treatment in a specialized eating disorder program at a university hospital’s child and adolescent psychiatry and psychosomatic medicine departments. Ninety patients (83.3%) had restrictive AN and 18 (16.7%) binge/purge AN.

RecAN participants were required to have maintained BMI ≥10^th^ age percentile (if <18 years) or ≥18.5 kg/m² (if ≥18 years) for at least six months, report regular menstruation, and show no recent restrictive eating, binge eating, or purging. HC participants were recruited from local middle schools, high schools, and universities; all were normal-weight, eumenorrheic, and exhibited normal eating behavior according to the SIAB-EX^20^. HC were additionally excluded if they had a history of underweight or any lifetime psychiatric disorder, including EDs, as assessed with the M.I.N.I. International Neuropsychiatric Interview^21^. Further participant details are summarized in the Supplementary Materials (SM 1).

### Clinical measures

BMI standard deviation scores (BMI-SDS), adjusted for age and sex, were calculated using German population reference data^22,23^. ED-related symptoms were quantified with the Eating Disorder Inventory-2 (EDI-2)^24^ core score, defined as the mean of the drive for thinness, body dissatisfaction, and bulimia subscales^25^. Depressive symptoms were assessed with the Beck Depression Inventory-II (BDI-II)^26^. IQ was estimated using age-appropriate short forms of the Wechsler intelligence scales (WIE^27^, or HAWIK-IV^28^ for participants aged ≤15 years). Socioeconomic status (SES) was derived from participants’ own (≥18 years) or their parents’/household educational and occupational information (range: 0 [lowest, leaving school without graduation] to 5 [highest, graduating from university])^29^.

Leptin concentrations in fasting serum samples collected between 7 and 9 a.m. at the same visit as immune marker assessment were measured with a commercially available enzyme-linked immunosorbent assay (ELISA) with intra- and inter-assay coefficients of variation below 6% (BioVendor Research and Diagnostic Products, Brno/Czech Republic). Leptin values were log_e_-transformed to approximate normality, with values below the assay’s lower limit of detection imputed using quantile regression imputation of left-censored data (QRILC)^30,31^. All study data were collected and managed using Research Electronic Data Capture (REDCap) tools hosted at Koordinierungszentrum für Klinische Studien Dresden (SM 1)^32,33^.

### Assessment of immune markers

Serum concentrations of immune markers were measured in peripheral venous blood, collected between 7 and 9 a.m. after an overnight fast, using the MSD V-PLEX Human Biomarker 40-Plex Kit (Meso Scale Discovery, Rockville/MD/USA). This kit comprises five panels covering 39 distinct (pro-/anti-)inflammatory, immunologic, chemotactic, vascular, and angiogenic markers. Since IL8 was represented twice, the standard IL8 assay was retained, whereas the assay for high IL8 concentrations (IL8-HA) was excluded (SM 2). Samples were analyzed within two assay lots, with AN-TP1/AN-TP2 sample pairs measured within the same lot. To account for potential lot-related variation, all immune marker analyses included assay lot as a covariate.

Immune markers were screened for quantifiability before statistical analysis. Markers with fewer than 50% of values within the dynamic range between the lower and upper limits of quantification (LLOQ ≤ value ≤ ULOQ) were excluded (SM 2-3, Table S1, Figure S1). Eight markers were removed on this basis: granulocyte-macrophage colony-stimulating factor (GM-CSF), IL1α, IL1β, IL4, IL5, IL13, macrophage inflammatory protein-1-alpha (MIP1α), and TNFβ (SM 3, Figure S1). The remaining 31 markers were included in inferential analyses (see Table 1 for marker listing, abbreviation definitions, and functional classification).

**Table 1.** Immune markers included in inferential analyses by functional classification.

| **Functional class<sup>a</sup>** | **Markers** |
|---|---|
| Inflammatory and immunoregulatory cytokines (including chemokine subclass) | Eotaxin (CCL11), eotaxin3 (CCL26), IFNγ, IL2, IL6, IL7, IL8 (CXCL8), IL10, IL12p70, IL12/IL23p40**<sup>b</sup>**, IL15, IL16, IL17A, IP10 (CXCL10), MCP1 (CCL2), MCP4 (CCL13), MDC (CCL22), MIP1β (CCL4), TARC (CCL17), TNFα |
| Acute-phase proteins | CRP, SAA |
| Endothelial adhesion molecules | ICAM1, VCAM1 |
| Angiogenesis-related growth factors and receptors | bFGF, Flt1, PlGF, Tie2, VEGF, VEGFC, VEGFD |

**<sup>a</sup>**Functional classes reflect predominant biological roles and are not mutually exclusive; several markers have pleiotropic functions across immune, metabolic, and vascular pathways<sup>46,62–65</sup>.
**<sup>b</sup>**IL12/IL23p40 denotes the shared p40 subunit of IL12 and IL23 and therefore does not quantify either intact heterodimeric cytokine.
*Abbreviations: bFGF, basic fibroblast growth factor; CCL, C-C motif chemokine ligand; CRP, C-reactive protein; CXCL, C-X-C motif chemokine ligand; Flt1, fms-like tyrosine kinase 1; ICAM1, intercellular adhesion molecule 1; IFNγ, interferon gamma; IL, interleukin; IL12p70, interleukin-12 p70; IL12/IL23p40, shared interleukin-12/interleukin-23 p40 subunit; IP10, interferon gamma-induced protein 10; MCP, monocyte chemoattractant protein; MDC, macrophage-derived chemokine; MIP1β, macrophage inflammatory protein-1 beta; PlGF, placental growth factor; SAA, serum amyloid A; TARC, thymus and activation-regulated chemokine; Tie2, tyrosine kinase with immunoglobulin-like and epidermal growth factor-like domains 2; TNFα, tumor necrosis factor alpha; VCAM1, vascular cell adhesion molecule 1; VEGF, vascular endothelial growth factor; VEGFC, vascular endothelial growth factor C; VEGFD, vascular endothelial growth factor D.*

### Statistical analyses

Analyses were performed in R version 4.4.2 (R Foundation for Statistical Computing, Vienna/Austria); the full analytical workflow is summarized in SM 2. For the main analysis, only quantifiable immune marker values within the dynamic range were retained; all retained values were log_e_-transformed to approximate normality.

For the main immune marker analysis (Figure 1, SM 2), random-intercept linear mixed-effects models (LMEs) were used with marker concentration as the outcome, study group (AN, RecAN, HC) and time point (TP1, TP2) as predictors, and age and assay lot as covariates. Prespecified contrasts of interest were AN-TP1 vs. HC, AN-TP2 vs. HC, RecAN vs. HC (cross-sectional), and AN-TP2 vs. AN-TP1 (longitudinal). Benjamini-Hochberg false discovery rate (FDR) correction^34^ was applied across all markers and contrasts. Effect sizes are reported as Cohen’s d. Volcano plots illustrate the magnitude and direction of the main cross-sectional (AN-TP1 vs. HC) and longitudinal (AN-TP2 vs. AN-TP1) effects based on log_2_-fold differences in estimated marginal means from the main LMEs (SM 4, Figure S2). For network-level visualization, these effects were mapped onto Homo sapiens protein-protein association networks from STRING^35^, which integrates confidence-weighted functional associations derived from experimental data, curated pathway and interaction databases, co-expression, genomic context, and text mining^35^. Networks were rendered in Cytoscape^36^ (Figure 2).

**Figure 1.**
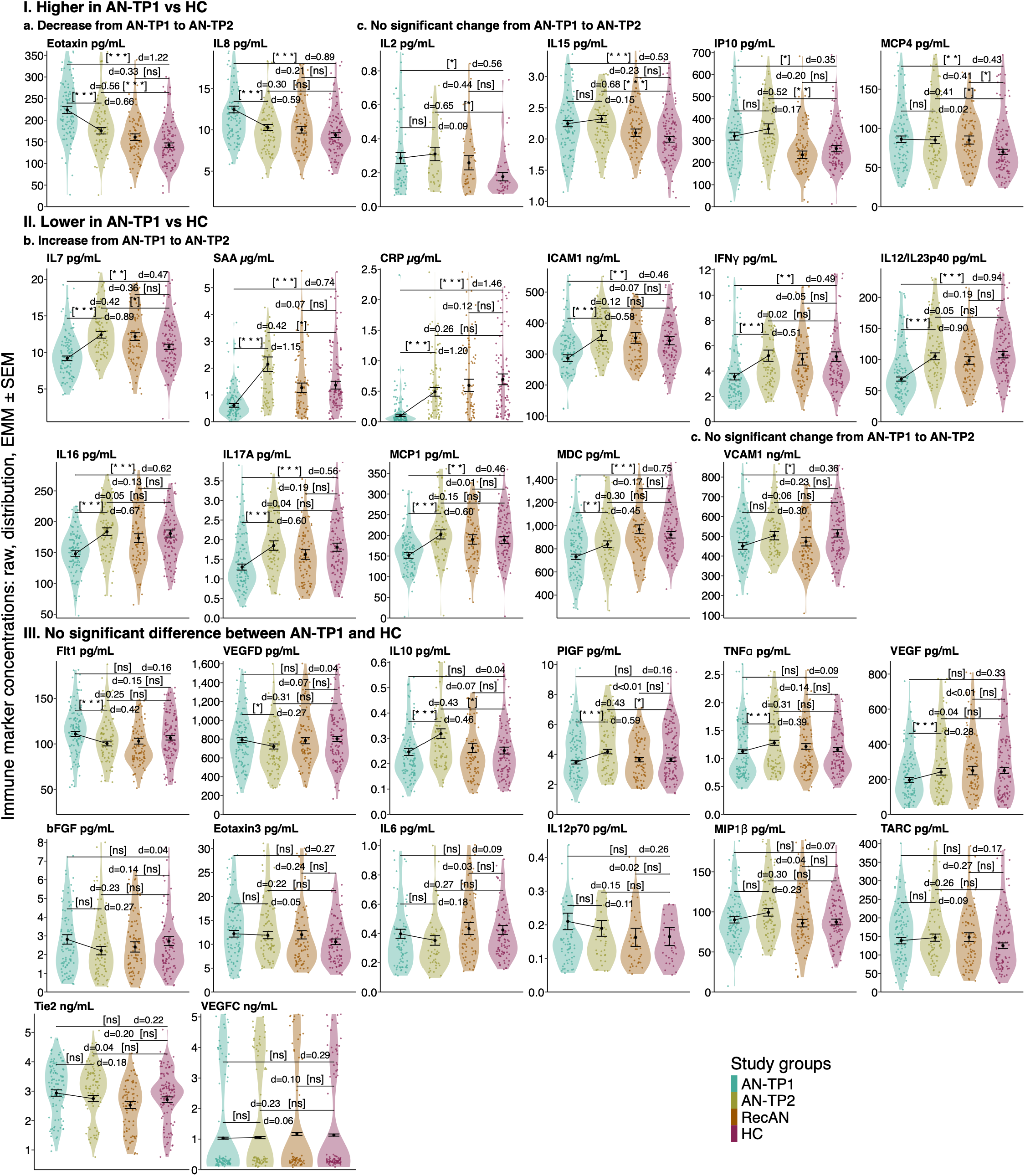
Cross-sectional and longitudinal differences in immune marker concentrations. *Abbreviations: EMM, estimated marginal mean; SEM, standard error of the mean.* Combined violin, jitter, and line plots illustrating raw data distributions (only values analyzed by the main model, i.e., concentrations within the dynamic assay range) alongside estimated marginal means (EMM) and their standard errors for immune marker concentrations across study groups AN-TP1/-TP2, RecAN, and HC (original scale). Cohort sizes: AN-TP1, n=108; AN-TP2, n=82 (a subset of AN-TP1); RecAN, n=84; HC, n=108. Contrast statistics were derived from the main LME model (main analysis, marker concentrations log_e_-transformed for analysis; SM 2). Study time points TP1 and TP2 in AN (longitudinal change) are connected by a black line. FDR-adjusted significance (FDR across all contrasts and all markers) and effect size estimate Cohen’s d are presented for contrasts. Significance levels: [***], FDR-q<0.001; [**], FDR-q<0.01; [*], FDR-q<0.05; [ns], nonsignificant. Patterns of immune marker differences were identified, grouped, and ordered as follows: (I) higher in AN-TP1 vs. HC; (II) lower in AN-TP1 vs. HC; and (III) no significant difference between AN-TP1 and HC. Subcategories reflect longitudinal changes within AN: (a) decrease from TP1 to TP2; (b) increase from TP1 to TP2; and (c) no significant change from TP1 to TP2.

**Figure 2.**
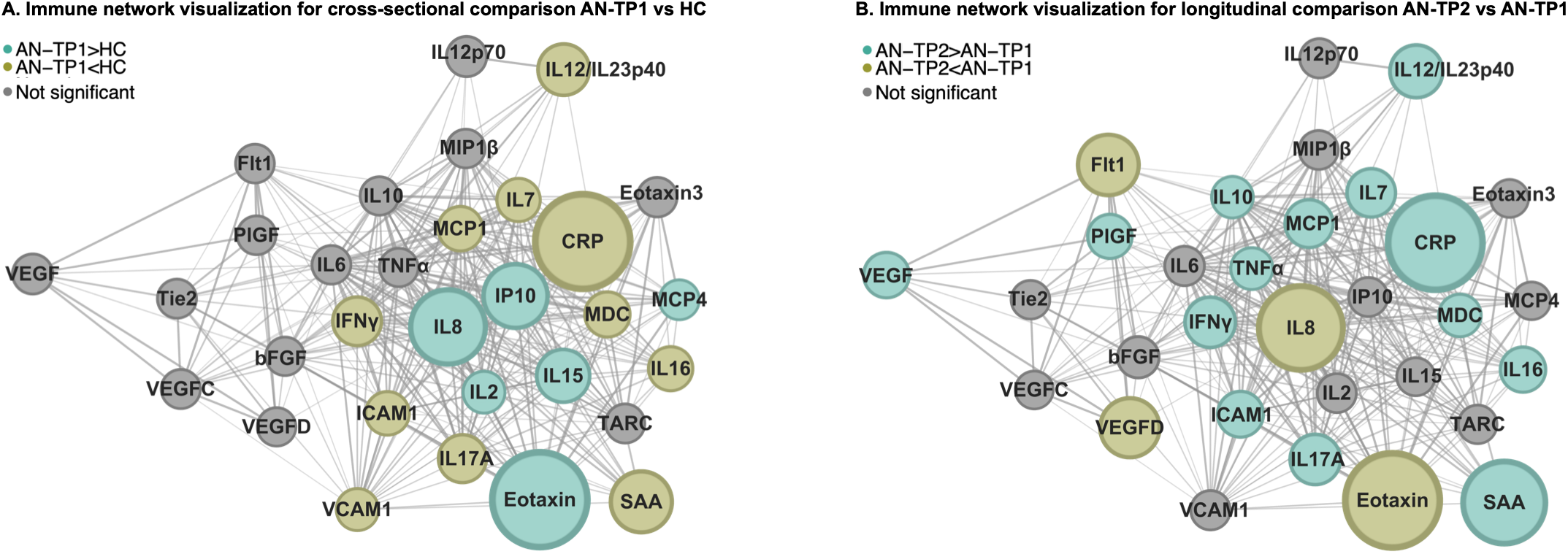
STRING network visualization of cross-sectionally and longitudinally altered immune markers. STRING^35^-derived Homo sapiens protein-protein association networks were generated in Cytoscape^36^ for the cross-sectional comparison (AN-TP1 vs. HC; panel A) and the longitudinal comparison (AN-TP2 vs. AN-TP1; panel B). The STRING protein network for immune markers in Homo sapiens is based on integrated, confidence-weighted functional associations derived from experimental data, curated pathway and interaction databases (e.g., KEGG, Reactome, BioGRID), co-expression, genomic context, and text mining^35^. Cohort sizes: AN-TP1, n=108; AN-TP2, n=82 (a subset of AN-TP1); RecAN, n=84; HC, n=108. Nodes represent individual immune markers. Node color indicates direction of change in the respective comparison: turquoise, higher in AN-TP1 than HC or higher in AN-TP2 than AN-TP1; khaki, lower in AN-TP1 than HC or lower in AN-TP2 than AN-TP1; grey, not significant. Node size reflects the magnitude of group differences in both AN-TP1 vs. HC (panel A) and AN-TP2 vs. AN-TP1 (panel B) comparisons, expressed as the absolute log₂-fold change, scaled separately within each comparison, with nonsignificant (grey) nodes shown at reduced size (see also SM 4, Figure S2). Edges, depicted as grey connecting lines, represent STRING-derived functional associations within the network.

Two sensitivity analyses were conducted. First, the main LMEs were repeated with additional adjustment for current cigarette smoking, clinical comorbidities, contraception, medication use during the preceding two weeks (psychoactive medication use was low; selective serotonin reuptake inhibitors: 3 AN-TP1, 2 AN-TP2, and 8 RecAN; mirtazapine: 1 RecAN), and physical activity (see SM 2 and 5, Table S2, Figure S3). Second, as a complementary, more inclusive analysis, marker concentrations outside the quantifiable range were also included. These values were treated as censored and imputed using a custom QRILC-initialized, bounded iterative procedure with robust regression-based prediction (10,000 iterations for each marker and censoring interval)^30,31^: marker concentrations <lower limit of detection (LLOD) and between LLOD and LLOQ were imputed within ln(LLOD×10⁻⁴) to ln(LLOD) and ln(LLOD) to ln(LLOQ), respectively, whereas concentrations >ULOQ were reflected to the left tail, imputed up to the conditional 99^th^ percentile of the fitted upper-tail distribution, and back-reflected. Bayesian mixed models were subsequently fitted to stabilize parameter estimation in the presence of imputed tail values and quantify posterior uncertainty. Models used observed and imputed marker values on the original assay scale, Student-t priors, four chains, and 2,000 iterations (1,000 warm-up iterations); uncertainty was summarized via highest posterior density credible intervals.

Follow-up clinical association analyses (SM 2 and 7, Table S3) were restricted to immune markers significant in the main analysis (Figure 1), which were examined as outcomes in general linear models (GLMs) within AN-TP1 and RecAN and in longitudinal LMEs across AN-TP1 and AN-TP2. Predictors included AN subtype, DOI (AN-TP1) or DOR (RecAN), BMI-SDS, leptin, ED-specific symptoms, and depressive symptoms. All models were adjusted for age and assay lot; leptin GLMs were additionally adjusted for BMI-SDS and longitudinal LMEs for ΔBMI-SDS.

## Results

### Sample characteristics

Descriptive characteristics of the analyzed sample are summarized in Table 2. IQ and SES did not differ between groups. As expected, AN-TP1 showed markedly lower BMI and BMI-SDS than HC, with substantial increases during inpatient weight-restoration that did not fully reach HC levels at AN-TP2 (mean±SD treatment duration: 84±21 days; BMI increase: 28.0±8.6%, range: 14.1-49.0%). RecAN also showed a slightly lower BMI-SDS than HC while remaining within the normal-weight range. Leptin was reduced in AN-TP1, increased during short-term weight-restoration, and did not differ significantly from HC at AN-TP2. Core ED-related and depressive symptoms were higher in AN-TP1 and decreased longitudinally but remained above HC levels at AN-TP2. Likewise, RecAN showed residual elevations in both symptom domains relative to HC. Additional clinical characteristics, including age at AN onset, DOI (AN) or DOR (RecAN), prevalence of cigarette smoking, co-occurring psychiatric and somatic conditions, contraception use, medications, and SIAB-EX-assessed physical activity levels, are presented in Tables 2 and S2.

**Table 2.** Descriptive statistics of the study sample.

| **Descriptive variable** | **Acute AN group before/after weight-restoration** |  | **Recovered group** | **Control group** | **Test statistics** |  |  | **Post-hoc contrasts** |
|  | **AN-TP1**<br>(n=108) | **AN-TP2**<br>(n=82) | **RecAN**<br>(n=84) | **HC**<br>(n=108) |  |  |  |  |
|  | *Mean ± SD* | *Mean ± SD* | *Mean ± SD* | *Mean ± SD* | *F<sub>(b/w \| w/n)</sub>* | *p<sub>(b/w \| w/n)</sub>* | *η<sub>p</sub><sup>2</sup><sub>(b/w \| w/n)</sub>* | *Significant at FDR-q<0.05* |
|---|---|---|---|---|---|---|---|---|
| Age (years) | 16.66 ± 3.18 | 16.50 ± 2.41 | 22.41 ± 3.67 | 18.42 ± 3.56 | 67.06 \| 896.32 | <0.001 \| <0.001 | 0.31 \| 0.92 | AN-TP1<HC (q<0.001); AN-TP2>AN-TP1 (q<0.001); AN-TP2<HC (q=0.001); RecAN>HC (q<0.001) |
| Age at onset of AN (years) | 14.55 ± 2.84 | n/a | 14.69 ± 2.11 | n/a | n/a | n/a | n/a | n/a |
| DOI / DOR (months) | 14.84 ± 19.11 | n/a | 53.46 ± 40.44 | n/a | n/a | n/a | n/a | n/a |
| IQ | 111.45 ± 12.38 | n/a | 112.41 ± 9.93 | 111.70 ± 8.74 | 0.20 | 0.817 | <0.01 | All ns |
| SES | 3.27 ± 0.87 | n/a | 3.02 ± 0.90 | 3.15 ± 1.09 | 1.21 | 0.300 | 0.01 | All ns |
| BMI (kg/m<sup>2</sup>) | 14.87 ± 1.38 | 19.10 ± 1.04 | 20.89 ± 1.87 | 21.04 ± 1.87 | 461.37 \| 1,208.09 | <0.001 \| <0.001 | 0.75 \| 0.94 | AN-TP1<HC (q<0.001); AN-TP2>AN-TP1 (q<0.001); AN-TP2<HC (q<0.001) |
| BMI-SDS | -3.16 ± 1.23 | -0.65 ± 0.54 | -0.47 ± 0.63 | -0.11 ± 0.60 | 426.02 \| 830.95 | <0.001 \| <0.001 | 0.72 \| 0.91 | AN-TP1<HC (q<0.001); AN-TP2>AN-TP1 (q<0.001); AN-TP2<HC (q<0.001); RecAN<HC (q=0.003) |
| Minimum lifetime BMI (kg/m<sup>2</sup>) | 14.49 ± 1.36 | n/a | 14.34 ± 1.52 | 19.68 ± 1.49 | 429.94 | <0.001 | 0.75 | AN-TP1<HC (q<0.001); RecAN<HC (q<0.001) |
| Leptin (µg/L) | 1.65 ± 2.31 | 12.25 ± 7.73 | 9.33 ± 5.63 | 12.74 ± 8.50 | 225.58 \| 416.15 | <0.001 \| <0.001 | 0.55 \| 0.71 | AN-TP1<HC (q<0.001); AN-TP2>AN-TP1 (q<0.001) |
| EDI-2 core score | 25.89 ± 7.10 | 24.17 ± 7.96 | 19.89 ± 6.94 | 15.36 ± 4.60 | 71.16 \| 6.25 | <0.001 \| 0.014 | 0.29 \| 0.05 | AN-TP1>HC (q<0.001); AN-TP2<AN-TP1 (q=0.014); AN-TP2>HC (q<0.001); RecAN>HC (q<0.001) |
| BDI-II total score | 24.34 ± 10.74 | 15.36 ± 11.26 | 8.01 ± 8.29 | 4.75 ± 5.77 | 142.84 \| 73.51 | <0.001 \| <0.001 | 0.45 \| 0.36 | AN-TP1>HC (q<0.001); AN-TP2<AN-TP1 (q<0.001); AN-TP2>HC (q<0.001); RecAN>HC (q=0.014) |

*Abbreviations: AN, participants with acute anorexia nervosa in the underweight state (TP1) and reassessed after short-term weight-restoration (TP2); BDI-II total score, total score of Beck Depression Inventory-II; BMI(-SDS), body mass index(-standard deviation score); DOI, duration of illness; DOR, duration of recovery; EDI-2 core score, averaged score comprising the core subscales drive for thinness, body dissatisfaction, and bulimia of Eating Disorder Inventory-2; FDR, false discovery rate; HC, healthy control participants; IQ, intelligence quotient; RecAN, long-term weight-recovered participants with a history of AN; SES, socioeconomic status.*
Mean value and standard deviation (SD) are stated for each variable and study group. Leptin concentrations are presented on the original scale, whereas statistical analyses were performed on log<sub>e</sub>-transformed values. Higher EDI-2 and BDI-II scores indicate greater symptom severity. Group differences were tested using general linear models (GLMs) for single-measure variables assessed at AN-TP1 only (IQ, SES, and minimum lifetime BMI) and linear mixed-effects models (LMEs) for repeated-measures variables assessed at both AN-TP1 and AN-TP2 (age, BMI, BMI-SDS, leptin, EDI-2 core score, and BDI-II total score). As model statistics (between-participants [b/w] | within-participant [w/n]), F-value, two-tailed p-value, and effect size estimate partial η² are reported. Significant (q<0.05) post-hoc pairwise contrasts are stated following false discovery rate (FDR)<sup>34</sup> adjustment across all contrasts of interest per variable.

### Serum immune profiles across nutritional states of AN

Patterns of immune marker alterations were grouped according to their cross-sectional differences between AN-TP1 and HC and their longitudinal trajectory in AN over the course of short-term weight-restoration (cross-sectional groups, I: higher [in AN-TP1 vs. HC], II: lower, III: no significant difference; longitudinal groups, a: decrease [from AN-TP1 to AN-TP2], b: increase, c: no significant change; Figures 1 and S2). Markers that were higher in AN-TP1 than HC and decreased during weight-restoration (group I.a) were eotaxin (AN-TP1 vs. HC: d=1.22; AN-TP2 vs. AN-TP1: d=0.66) and IL8 (d=0.89; d=0.59). Markers that were higher in AN-TP1 than HC without significant longitudinal change (group I.c) were IL2 (d=0.56), IL15 (d=0.53), IP10 (d=0.35), and MCP4 (d=0.43). Following short-term weight-restoration (AN-TP2), IL8 no longer differed significantly from HC. However, eotaxin remained significantly higher in AN-TP2 than HC despite its longitudinal decrease, as did IL2, IL15, IP10, and MCP4 (d-range=0.41-0.68; Figure 1).

Immune markers that were lower in AN-TP1 and increased during weight-restoration (group II.b) were CRP (d=1.46; d=1.20), ICAM1 (d=0.46; d=0.58), IFNγ (d=0.49; d=0.51), IL7 (d=0.47; d=0.89), IL12/IL23p40 (d=0.94; d=0.90), IL16 (d=0.62; d=0.67), IL17A (d=0.56; d=0.60), MCP1 (d=0.46; d=0.60), MDC (d=0.75; d=0.45), and SAA (d=0.74; d=1.15). Notably, IL7 and SAA exhibited an overshooting response, exceeding HC levels at AN-TP2 (both d=0.42; Figure 1). VCAM1 was lower in AN-TP1 without a significant longitudinal change (group II.c; d=0.36).

Overall, 14 of the 31 analyzed immune markers showed no significant cross-sectional difference between AN-TP1 and HC (group III): bFGF, eotaxin3, Flt1, IL6, IL10, IL12p70, MIP1β, PlGF, TARC, Tie2, TNFα, VEGF, VEGFC, and VEGFD (d-range=0.04-0.33). However, several of these markers changed longitudinally in AN. Specifically, Flt1 (d=0.42) and VEGFD (d=0.27) decreased from AN-TP1 to AN-TP2, whereas IL10 (d=0.46), PlGF (d=0.59), TNFα (d=0.39), and VEGF (d=0.28) increased. At AN-TP2, IL10 and PlGF were elevated relative to HC (both d=0.43; Figure 1). While immune marker alterations were partly attenuated after short-term weight-restoration (AN-TP2), most marker concentrations in the independent RecAN group did not differ significantly from HC, except for elevated MCP4 (d=0.41; Figure 1).

Consistent with the alteration patterns described above, volcano plots (SM 4, Figure S2) identified eotaxin and IL8 as the most prominent elevations in AN-TP1 vs. HC, reflecting a combination of larger differences in model-estimated means and stronger statistical significance. By contrast, CRP, followed by IL12/IL23p40, SAA, and MDC, showed the most pronounced reductions in AN-TP1 vs. HC. During weight-restoration, the most prominent changes were decreases in IL8 and eotaxin and increases in CRP, IL12/IL23p40, SAA, IL7, and IL16 (SM 4, Figure S2).

### Network contextualization

STRING/Cytoscape network visualization^35^ mapped the observed effects onto a reference *Homo sapiens* protein-protein interaction network comprising 31 nodes (representing individual markers) and 323 edges (representing connections), providing prior-knowledge context for the measured effects (Figure 2). Given the same underlying STRING protein-association query^35^, node connectivity was identical for the cross-sectional and longitudinal visualizations. In the STRING network, IL6 showed the highest connectivity (30 edges), followed by IFNγ, IL8, IL10, MCP1, and TNFα (29 edges each), and ICAM1 and IP10 (26 edges each), representing the most highly connected inflammatory-immunomodulatory nodes^35^.

### Sensitivity analyses

The supplementary covariate-adjusted LMEs (SM 5, Figure S3) largely corroborated the main findings. All longitudinal effects between AN-TP1 and AN-TP2 remained significant after accounting for additional covariates (SM 5, Table S2). However, the cross-sectional AN-TP1 vs. HC differences in IL2, IP10, MCP1, and MCP4 were no longer significant. At AN-TP2, a few differences, including eotaxin and MCP4, also lost significance (Figure 1 vs. S3).

Furthermore, Bayesian sensitivity models (SM 6, Figure S4) provided very strong evidence for higher eotaxin and IL8 and lower IL12/IL23p40 in AN-TP1 vs. HC, with eotaxin and IL8 decreasing and IL12/IL23p40 increasing longitudinally within AN (all Bayes factors [BFs] >1,000). Nevertheless, Bayesian evidence favored the null hypothesis for cross-sectional IL2 differences (AN-TP1 vs. HC: BF_10_=0.23, AN-TP2 vs. HC: BF_10_=0.15) and for the IL17A difference between AN-TP1 and HC (BF_10_=0.19; SM 6, Figure S4), despite all three contrasts reaching significance in the main analysis (Figure 1). Conversely, Bayesian models provided evidence for additional AN-TP2 vs. HC differences, notably higher IL16 (BF_10_=165.95) and VEGF (BF_10_=16.32; SM 6, Figure S4), despite nonsignificant main LMEs (Figure 1).

### Clinical associations

After FDR correction, lower BMI-SDS in AN-TP1 was associated with higher IL8 and lower IL12/IL23p40, whereas lower leptin was associated with lower IL12/IL23p40 and IL17A, independent of BMI-SDS. Longitudinally within AN, increases in leptin were associated with increases in IL12/IL23p40, independent of ΔBMI-SDS. Neither ED-specific nor depressive symptoms showed significant associations with the tested immune markers in AN-TP1, longitudinally within AN, or in RecAN (SM 7, Table S3). No significant clinical associations were observed for MCP4, the only marker tested in RecAN (SM 7, Table S3).

## Discussion

In the present study, we comprehensively investigated immune markers across acute AN, short-term weight-restoration, and long-term recovery in a large, rigorously phenotyped sample of girls and young women with low psychoactive medication use. Rather than supporting generalized systemic inflammatory activation, our findings indicate a complex immunomodulatory pattern, characterized by concurrent increases and decreases across immune pathways. In acute AN, concentrations of the chemokines IL8, MCP4, and eotaxin and the immunomodulatory cytokine IL15 were elevated, whereas the inflammatory cytokines IFNγ and IL17A and the shared p40 subunit of IL12 and IL23 were reduced. The acute-phase proteins CRP and SAA were also markedly reduced, potentially reflecting a blunted hepatic acute-phase response in the undernourished state. During short-term weight-restoration, immune markers followed distinct trajectories: several acute alterations moved toward HC levels (e.g., IL8, CRP, IL12/IL23p40), whereas eotaxin remained elevated, and IL7 and SAA exceeded HC levels at AN-TP2. Some markers without significant baseline differences from HC also changed longitudinally (e.g., IL10, Flt1), collectively indicating shifts in the circulating immune marker profile. Marker concentrations in RecAN largely resembled those in HC. The overall pattern was supported by covariate-adjusted and Bayesian sensitivity analyses and further contextualized by network-based analysis. Together, our findings support a predominantly state-related immune profile in AN, with pronounced changes during approximately three months of weight-restoration and only one marker (MCP4) differing significantly from HC in the RecAN group.

Our cross-sectional findings did not show generalized pro-inflammatory activation. In particular, TNFα and IL6 were not elevated in patients with acute AN compared with HC, contrary to our directional hypothesis for IL6 and prior evidence reporting higher concentrations of both cytokines in AN^7,15^. However, our findings of elevated IL15 and reduced IL7 concentrations in acute AN, both cytokines with immunoregulatory and homeostatic functions, are consistent with our hypotheses and with the results of recent meta-analyses^6,7,15,16^. Biologically, acute AN displayed a mixed immune profile, with selectively elevated chemotactic and immunomodulatory mediators alongside reductions in mediators involved in lymphocyte homeostasis and lymphoid-myeloid immune regulation.

Among the markers elevated in acute AN, the chemokines IL8, eotaxin, and MCP4 mediate leukocyte recruitment: IL8 promotes neutrophil recruitment and activation^37^, eotaxin facilitates eosinophil trafficking^38^, and MCP4 recruits multiple leukocyte populations, including monocytes and T helper 2 cells^39^. IL15, in turn, is a pleiotropic cytokine that supports natural killer cell and memory T-cell homeostasis and has been implicated in metabolic regulation^40^.

By contrast, among the most functionally central examples of markers with lower circulating concentrations in acute AN were IL7, which supports lymphocyte development and is essential for the survival and maintenance of naïve and memory T-cells^41,42^; IL17A, which promotes neutrophil recruitment, antimicrobial defense, mucosal barrier function, and hypothalamic regulation of food intake^10,43^; IFNγ, a major effector cytokine driving macrophage activation and cellular host defense^44^; and the shared p40 subunit of IL12 and IL23, implicated in IL12/IFNγ- and IL23/IL17-mediated immunity^45^. However, the IL17A and p40 findings warrant caution: the acute IL17A difference was not supported by the Bayesian sensitivity analysis, and p40 concentrations do not directly quantify intact IL12 or IL23.

In addition, CRP and SAA concentrations were reduced in acute AN. One possible explanation is altered acute-phase signaling, potentially through a blunted hepatic acute-phase protein response during caloric and substrate deprivation in an underweight state^46^, although this mechanism was not directly assessed in the present study. Such acute-phase signaling alterations might help explain why AN often lacks a broad peripheral inflammatory signature despite substantial biological stress^6,7,16,46^.

Taken together, the observed divergent immune pattern in acutely underweight AN— reduced IL7, IL12/IL23p40, IFNγ, and IL17A alongside elevated IL15 and selected chemokines, particularly IL8 and eotaxin—points to differential responses across immune circuits to severe nutritional deprivation, including relative enhancement of selected chemotactic signals. Rather than reflecting generalized immune suppression, a uniform biosynthetic deficit, or a uniform shift in innate or adaptive immunity, the immune profile identified here in acute AN suggests selective remodeling of immune signaling and homeostasis. This interpretation also appears compatible with evidence that infection rates in acute AN are not invariably elevated despite severe undernutrition^47^.

The longitudinal findings indicate that short-term nutritional rehabilitation in AN entails substantial reconfiguration of the acute immune profile. Over the course of short-term weight-restoration, initially elevated chemokines such as IL8 and eotaxin declined, whereas the acute-phase proteins CRP and SAA and several immunoregulatory markers, including IL7, IL17A, IFNγ, and IL12/IL23p40, increased, consistent with a shift in circulating mediators involved in immune homeostasis, lymphoid-myeloid immune regulation, and acute-phase signaling. Moreover, the cytokines IL10 and TNFα and the angiogenesis-related markers VEGF and PlGF increased longitudinally, whereas the angiogenesis-related markers Flt1 and VEGFD decreased, further underscoring a broader reconfiguration beyond simple reversal of the marker alterations observed in acute AN. These divergent changes may reflect adaptations in vascular signaling during nutritional rehabilitation, with IL8 providing a potential link between immune and angiogenic pathways^48^, although angiogenesis itself was not assessed in the present study.

Notably, several markers with the largest acute alterations also showed some of the largest longitudinal changes in the opposite direction (e.g., IL8, eotaxin, IL12/IL23p40, CRP, SAA), indicating partial short-term reversal of selected acute-state alterations. Similar “bounce-back” effects have been reported for cortical and amygdala brain structural alterations during short-term weight-restoration^49–51^. Taken together, these findings extend, and partly challenge, the limited longitudinal literature in AN, which has focused largely on IL6, with evidence for its modest decrease during weight-restoration remaining inconclusive^6,18,52^ and not replicated in our study.

Pronounced marker changes during weight-restoration, together with the largely HC-like immune profile in RecAN, suggest a state- rather than trait-related immune pattern^53,54^. Although elevations in eotaxin, IL2, IL15, IP10, and MCP4 persisted at AN-TP2 relative to HC (eotaxin, IL2, and MCP4 not consistently supported by sensitivity analyses), only MCP4 was significantly elevated in long-term recovered individuals. This pattern suggests partial short-term attenuation of immune alterations and possible long-term normalization, although the cross-sectional RecAN comparison cannot directly confirm the latter.

The network analysis provided systems-level context for the observed immune alterations in AN. Both cross-sectional and longitudinal network visualizations showed that the significantly altered markers were not isolated findings but mapped onto a densely interconnected STRING protein-association network spanning inflammatory, chemotactic, endothelial, and angiogenic functions. Among others, IFNγ, IL8, IL10, MCP1, and TNFα occupied highly connected positions within the network^35,55–57^. Nevertheless, STRING-based networks capture prior knowledge on functional associations among human proteins^35,55–57^ and therefore do not represent a data-driven or causal network structure specific to AN.

Follow-up clinical association analyses suggested immune-metabolic links: in acute AN, more severe underweight (captured with BMI-SDS) was associated with higher IL8 and lower IL12/IL23p40. In addition, hypoleptinemia, a key neuroendocrine marker of nutritional state^58^, was associated with lower IL12/IL23p40 and IL17A independent of the degree of underweight, while longitudinal increases in leptin tracked increases in IL12/IL23p40 independent of concurrent weight gain. The observed leptin associations may connect nutritional state with selective immune alterations, consistent with experimental evidence for immunomodulatory functions of leptin, including effects on antigen-presenting cells and T-cell responses^59,60^. By contrast, neither ED-specific nor depressive symptoms were associated with immune marker alterations in acute AN, during short-term weight-restoration, or, for MCP4, in RecAN. Overall, cross-sectional and longitudinal immune marker alterations in AN were primarily related to nutritional and endocrine states rather than to symptom measures.

Strengths of the present study include the comparatively large sample with low recent psychoactive medication use; the integrated assessment of acute and short-term weight-restored AN, long-term recovered AN, and HC; standardized fasting morning sampling; and sensitivity analyses using both covariate-adjusted and Bayesian approaches. We explicitly considered a range of potential confounders previously discussed in this field, for instance, smoking status, co-existing psychiatric and somatic diagnoses, contraception, medication use, and physical activity levels^6^, largely supporting the robustness of the observed immune patterns. Methodological heterogeneity in accounting for demographic and clinical confounders may partly explain the inconsistencies in immune marker findings across previous reports^7,11,15,18,19^. Study limitations include restriction to girls and young women who identified as White, limited power for AN subtype-specific analyses, and assay range constraints requiring the a priori exclusion of eight of 39 immune markers because a high proportion of values fell outside the quantifiable range. Furthermore, serum VEGF concentrations may be influenced by platelet release during clotting^61^, limiting their interpretation as a measure of circulating VEGF availability. Moreover, although our study included individuals with long-term recovery from AN, patients with a chronic course of AN were not represented. More broadly, serum marker concentrations do not establish functional immune competence or exclude impaired immune responses. Finally, more frequent assessments during weight-restoration and longitudinal assessments in controls would help clarify the timing and specificity of immune marker changes in AN.

### Conclusions

The present findings support a state-dependent selective reorganization of peripheral immunity in AN rather than generalized inflammation or immune suppression. Acute AN was characterized by divergent chemotactic and immunoregulatory marker alterations, which were linked to underweight severity and hypoleptinemia, potentially reflecting differential responses of distinct immune circuits to severe nutritional deprivation. Furthermore, the bidirectional marker changes during short-term weight-restoration suggest a nonuniform shift in the peripheral immune profile. By contrast, long-term recovery from AN was associated with immune profiles largely comparable to those of healthy individuals. Clinically, this argues against reliance on single immune biomarkers and instead supports interpretation of multi-marker patterns within the metabolic and illness-stage context^6,7,35^. Overall, our longitudinal and network-level findings provide an integrated framework for understanding metabolically associated immune alterations across nutritional states in AN.

## Acknowledgements

The authors express their gratitude to all junior researchers and student research assistants for their help with participant recruitment and data collection. The authors thank all study participants for their cooperation.

## Data and code availability

De-identified participant data and analysis code are available from the corresponding author upon reasonable request, subject to applicable data protection requirements and institutional approval.

## Authorship statement

Marie-Louis Wronski: conceptualization, investigation, data curation, methodology, formal analysis, software, visualization, writing – original draft; Friederike I. Tam: conceptualization, investigation, data curation, methodology, formal analysis, software, writing—review & editing, supervision, project administration; Ben Wielockx: resources, investigation, data curation, writing—review & editing; Deepika Watts: resources, investigation, data curation, writing— review & editing; Klaas Bahnsen: investigation, data curation, methodology, writing—review & editing; Michaela Ohme: investigation, writing—review & editing; Luca Sforzini: methodology, software, writing—review & editing, supervision; Giulia Lombardo: methodology, writing—review & editing, supervision; Claudia Förster Ribet: investigation, writing—review & editing; Sophie Wagner: investigation, writing—review & editing; Francesca Bartoli-Leonard: methodology, software, writing—review & editing; Courtney Worrell: writing— review & editing; Katrin Gramatke: investigation, resources, writing—review & editing; Paul Ruser: investigation, resources, writing—review & editing; Min Ae Lee-Kirsch: methodology, validation, writing—review & editing; Veit Roessner: investigation, resources, writing—review & editing; Carmine M. Pariante: methodology, validation, writing—review & editing, supervision; Stefan Ehrlich: conceptualization, investigation, methodology, validation, resources, funding acquisition, writing—review & editing, supervision, project administration.

## Declaration of competing interests

Friederike Tam received funding from the Medical Faculty of the Technische Universität Dresden (“Habilitation Funding for Women”). Luca Sforzini and Carmine M. Pariante are supported by the National Institute for Health and Care Research Biomedical Research Centre: Maudsley, South London and Maudsley NHS Foundation Trust, London, United Kingdom. Luca Sforzini, Giulia Lombardo, Courtney Worrell, and Carmine M. Pariante are supported by the Wellcome Trust (ASPIRE: advanced stratification of people with depression based on inflammation; Grant No. 303012/Z/23/Z). Veit Roessner has received payment for consulting and writing activities from Lilly, Novartis, and Shire Pharmaceuticals/Takeda, lecture honoraria from Lilly, Novartis, Shire Pharmaceuticals/Takeda, and Medice Pharma, and support for research from Novartis and Shire Pharmaceuticals/Takeda. Veit Roessner has carried out (and is currently carrying out) clinical trials in cooperation with the Novartis, Shire Pharmaceuticals/Takeda, and Otsuka companies. Veit Roessner has no financial relationship with the organizations that sponsored the research. All other authors declare no biomedical financial interests or potential conflicts of interest.

Mean value and standard deviation (SD) are stated for each variable and study group. Leptin concentrations are presented on the original scale, whereas statistical analyses were performed on log_e_-transformed values. Higher EDI-2 and BDI-II scores indicate greater symptom severity. Group differences were tested using general linear models (GLMs) for single-measure variables assessed at AN-TP1 only (IQ, SES, and minimum lifetime BMI) and linear mixed-effects models (LMEs) for repeated-measures variables assessed at both AN-TP1 and AN-TP2 (age, BMI, BMI-SDS, leptin, EDI-2 core score, and BDI-II total score). As model statistics (between-participants [b/w] | within-participant [w/n]), F-value, two-tailed p-value, and effect size estimate partial η² are reported. Significant (q<0.05) post-hoc pairwise contrasts are stated following false discovery rate (FDR)^34^ adjustment across all contrasts of interest per variable.

