## Supplementary Material for "Serum immune profiles across nutritional states in girls and young women with anorexia nervosa"

### *SM 1 Participants and research data management*

The following exclusion criteria applied to all study participants (AN-TP1 and AN-TP2, participants with acute anorexia nervosa [AN]; RecAN, long-term weight-recovered participants with a history of AN; HC, healthy control participants):

- Any history of organic brain syndrome, schizophrenia, bipolar disorder, or psychosis not otherwise specified,
- Substance abuse/dependence,
- Anemia,
- Pregnancy or breastfeeding,
- Consumption of any psychoactive medication within four weeks prior to the study (except for selective serotonin reuptake inhibitors [SSRIs] and mirtazapine in AN and RecAN participants)
- IQ below 85.

Further, current or former underweight was excluded in HC (i.e., current BMI $<10^{th}$ age percentile [for participants aged $<18$ years] or $<18.5 kg/m^2$ [for participants aged $\geq 18$ years], minimal lifetime BMI $<10^{th}$ age percentile [for participants aged $<18$ years] or $<17.5 kg/m^2$ [for participants aged $\geq 18$ years]). In both RecAN and HC, obesity was excluded (i.e., BMI $\geq 95^{th}$ age percentile [for participants aged $<18$ years] or $\geq 30 kg/m^2$ [for participants aged $\geq 18$ years]).

Demographic and clinical data were managed using the web-based tool Research Electronic Data Capture (REDCap)[1,2]. REDCap is a secure, web-based software platform designed to support data capture for research studies, providing an intuitive interface for validated data capture; audit trails for tracking data manipulation and export procedures; automated export procedures for seamless data downloads to common statistical packages; and procedures for data integration and interoperability with external sources[1,2].

### *SM 2 Analyses flow scheme*

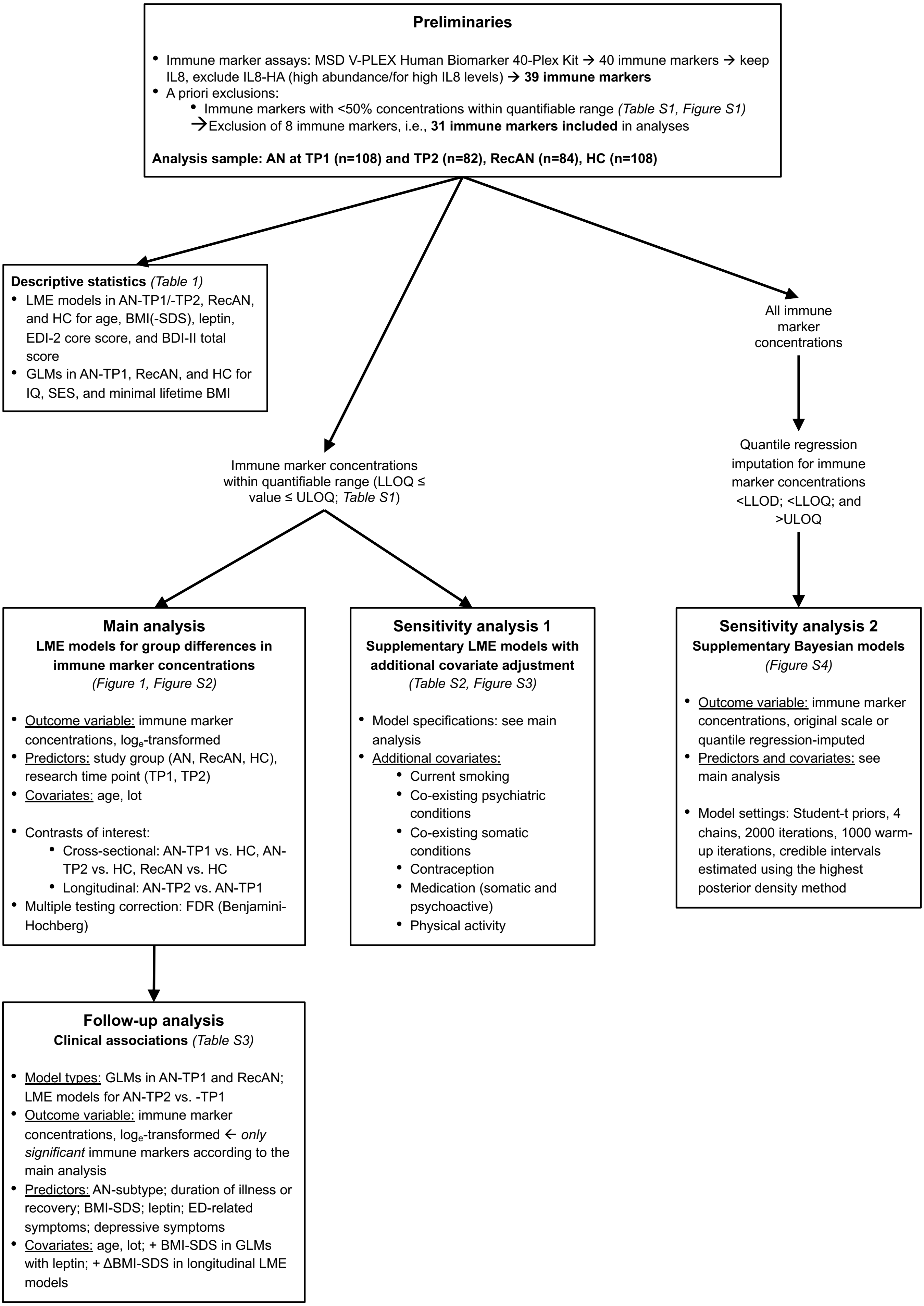

*Abbreviations: AN, participants with acute anorexia nervosa in the underweight state (TP1) and reassessed after short-term weight-restoration (TP2); BDI-II total score, total score of Beck Depression Inventory-II; BMI(-SDS), body mass index(-standard deviation score); ED, eating disorder; EDI-2 core score, averaged score comprising the core subscales drive for thinness, body dissatisfaction, and bulimia of Eating Disorder Inventory-2; FDR, false discovery rate; GLM, general linear model; HC, healthy control participants; IL8, interleukin-8; IQ, intelligence quotient; LLOD, lower limit of detection; LLOQ, lower limit of quantification; LME, linear mixed-effects model; RecAN, long-term weight-recovered participants with a history of AN; SES, socioeconomic status; ULOQ, upper limit of quantification.*

### *SM 3 Immune marker assessment*

**Table S1. Analytical procedures according to immune marker assay detection and quantification limits.**

| Immune marker | Detection range specifications[a] | n | % | Handling strategy |
|---|---|---|---|---|
| CRP | Within dynamic range (LLOQ ≤ value ≤ ULOQ) | 380 | 99.48 | Inclusion in main analysis: original values → $\log_e$-transformation |
| CRP | Detectable but not quantifiable range (LLOD ≤ value < LLOQ) | 2 | 0.52 | Exclusion from main analysis (inclusion in supplementary Bayesian analysis: QR-imputation) |
| Eotaxin | Within dynamic range (LLOQ ≤ value ≤ ULOQ) | 382 | 100.00 | Inclusion in main analysis: original values → $\log_e$-transformation |
| Eotaxin3 | Within dynamic range (LLOQ ≤ value ≤ ULOQ) | 363 | 95.03 | Inclusion in main analysis: original values → $\log_e$-transformation |
| Eotaxin3 | Detectable but not quantifiable range (LLOD ≤ value < LLOQ) | 19 | 4.97 | Exclusion from main analysis (inclusion in supplementary Bayesian analysis: QR-imputation) |
| bFGF | Within dynamic range (LLOQ ≤ value ≤ ULOQ) | 381 | 99.74 | Inclusion in main analysis: original values → $\log_e$-transformation |
| bFGF | Detectable but not quantifiable range (LLOD ≤ value < LLOQ) | 1 | 0.26 | Exclusion from main analysis (inclusion in supplementary Bayesian analysis: QR-imputation) |
| Flt1 | Within dynamic range (LLOQ ≤ value ≤ ULOQ) | 382 | 100.00 | Inclusion in main analysis: original values → $\log_e$-transformation |
| GM-CSF | Within dynamic range (LLOQ ≤ value ≤ ULOQ) | 42 | 10.99 | A-priori exclusion of this immune marker (<50% of values quantifiable) |
| GM-CSF | Detectable but not quantifiable range (LLOD ≤ value < LLOQ) | 208 | 54.45 | |
| GM-CSF | Below the limit of detection (value < LLOD) | 132 | 34.55 | |
| ICAM1 | Within dynamic range (LLOQ ≤ value ≤ ULOQ) | 382 | 100.00 | Inclusion in main analysis: original values → $\log_e$-transformation |
| IFNγ | Within dynamic range (LLOQ ≤ value ≤ ULOQ) | 382 | 100.00 | Inclusion in main analysis: original values → $\log_e$-transformation |
| IL1α | Within dynamic range (LLOQ ≤ value ≤ ULOQ) | 76 | 19.90 | A-priori exclusion of this immune marker (<50% of values quantifiable) |
| IL1α | Detectable but not quantifiable range (LLOD ≤ value < LLOQ) | 26 | 6.81 | |
| IL1α | Below the limit of detection (value < LLOD) | 280 | 73.30 | |
| IL1β | Within dynamic range (LLOQ ≤ value ≤ ULOQ) | 15 | 3.93 | A-priori exclusion of this immune marker (<50% of values quantifiable) |
| IL1β | Detectable but not quantifiable range (LLOD ≤ value < LLOQ) | 9 | 2.36 | |

| Immune marker | Detection range specifications[a] | n | % | Handling strategy |
|---|---|---|---|---|
| IL1β | Below the limit of detection (value < LLOD) | 358 | 93.72 | |
| IL2 | Within dynamic range (LLOQ ≤ value ≤ ULOQ) | 196 | 51.31 | Inclusion in main analysis: original values → $\log_e$-transformation |
| IL2 | Detectable but not quantifiable range (LLOD ≤ value < LLOQ) | 69 | 18.06 | Exclusion from main analysis (inclusion in supplementary Bayesian analysis: QR-imputation) |
| IL2 | Below the limit of detection (value < LLOD) | 117 | 30.63 | Exclusion from main analysis (inclusion in supplementary Bayesian analysis: QR-imputation) |
| IL4 | Within dynamic range (LLOQ ≤ value ≤ ULOQ) | 132 | 34.55 | A-priori exclusion of this immune marker (<50% of values quantifiable) |
| IL4 | Detectable but not quantifiable range (LLOD ≤ value < LLOQ) | 168 | 43.98 | |
| IL4 | Below the limit of detection (value < LLOD) | 82 | 21.47 | |
| IL5 | Within dynamic range (LLOQ ≤ value ≤ ULOQ) | 173 | 45.29 | A-priori exclusion of this immune marker (<50% of values quantifiable) |
| IL5 | Detectable but not quantifiable range (LLOD ≤ value < LLOQ) | 68 | 17.80 | |
| IL5 | Below the limit of detection (value < LLOD) | 141 | 36.91 | |
| IL6 | Within dynamic range (LLOQ ≤ value ≤ ULOQ) | 321 | 84.03 | Inclusion in main analysis: original values → $\log_e$-transformation |
| IL6 | Detectable but not quantifiable range (LLOD ≤ value < LLOQ) | 52 | 13.61 | Exclusion from main analysis (inclusion in supplementary Bayesian analysis: QR-imputation) |
| IL6 | Below the limit of detection (value < LLOD) | 9 | 2.36 | Exclusion from main analysis (inclusion in supplementary Bayesian analysis: QR-imputation) |
| IL7 | Within dynamic range (LLOQ ≤ value ≤ ULOQ) | 382 | 100.00 | Inclusion in main analysis: original values → $\log_e$-transformation |
| IL8 | Within dynamic range (LLOQ ≤ value ≤ ULOQ) | 382 | 100.00 | Inclusion in main analysis: original values → $\log_e$-transformation |
| IL10 | Within dynamic range (LLOQ ≤ value ≤ ULOQ) | 381 | 99.74 | Inclusion in main analysis: original values → $\log_e$-transformation |
| IL10 | Detectable but not quantifiable range (LLOD ≤ value < LLOQ) | 1 | 0.26 | Exclusion from main analysis (inclusion in supplementary Bayesian analysis: QR-imputation) |
| IL12/IL23 p40 | Within dynamic range (LLOQ ≤ value ≤ ULOQ) | 382 | 100.00 | Inclusion in main analysis: original values → $\log_e$-transformation |
| IL12p70 | Within dynamic range (LLOQ ≤ value ≤ ULOQ) | 199 | 52.09 | Inclusion in main analysis: original values → $\log_e$-transformation |

| Immune marker | Detection range specifications[a] | n | % | Handling strategy |
| --- | --- | --- | --- | --- |
| IL12p70 | Detectable but not quantifiable range (LLOD ≤ value < LLOQ) | 124 | 32.46 | Exclusion from main analysis (inclusion in supplementary Bayesian analysis: QR-imputation) |
| IL12p70 | Below the limit of detection (value < LLOD) | 59 | 15.45 | Exclusion from main analysis (inclusion in supplementary Bayesian analysis: QR-imputation) |
| IL13 | Within dynamic range (LLOQ ≤ value ≤ ULOQ) | 79 | 20.68 | A-priori exclusion of this immune marker (<50% of values quantifiable) |
| IL13 | Detectable but not quantifiable range (LLOD ≤ value < LLOQ) | 106 | 27.75 | |
| IL13 | Below the limit of detection (value < LLOD) | 197 | 51.57 | |
| IL15 | Within dynamic range (LLOQ ≤ value ≤ ULOQ) | 382 | 100.00 | Inclusion in main analysis: original values → $\log_e$-transformation |
| IL16 | Within dynamic range (LLOQ ≤ value ≤ ULOQ) | 382 | 100.00 | Inclusion in main analysis: original values → $\log_e$-transformation |
| IL17A | Within dynamic range (LLOQ ≤ value ≤ ULOQ) | 380 | 99.48 | Inclusion in main analysis: original values → $\log_e$-transformation |
| IL17A | Detectable but not quantifiable range (LLOD ≤ value < LLOQ) | 2 | 0.52 | Exclusion from main analysis (inclusion in supplementary Bayesian analysis: QR-imputation) |
| IP10 | Within dynamic range (LLOQ ≤ value ≤ ULOQ) | 381 | 99.74 | Inclusion in main analysis: original values → $\log_e$-transformation |
| IP10 | Above quantifiable range (value > ULOQ) | 1 | 0.26 | Exclusion from main analysis (inclusion in supplementary Bayesian analysis: QR-imputation) |
| MCP1 | Within dynamic range (LLOQ ≤ value ≤ ULOQ) | 382 | 100.00 | Inclusion in main analysis: original values → $\log_e$-transformation |
| MCP4 | Within dynamic range (LLOQ ≤ value ≤ ULOQ) | 381 | 99.74 | Inclusion in main analysis: original values → $\log_e$-transformation |
| MCP4 | Detectable but not quantifiable range (LLOD ≤ value < LLOQ) | 1 | 0.26 | Exclusion from main analysis (inclusion in supplementary Bayesian analysis: QR-imputation) |
| MDC | Within dynamic range (LLOQ ≤ value ≤ ULOQ) | 382 | 100.00 | Inclusion in main analysis: original values → $\log_e$-transformation |
| MIP1α | Within dynamic range (LLOQ ≤ value ≤ ULOQ) | 93 | 24.35 | A-priori exclusion of this immune marker (<50% of values quantifiable) |
| MIP1α | Detectable but not quantifiable range (LLOD ≤ value < LLOQ) | 244 | 63.87 | |
| MIP1α | Below the limit of detection (value < LLOD) | 45 | 11.78 | |
| MIP1β | Within dynamic range (LLOQ ≤ value ≤ ULOQ) | 380 | 99.48 | Inclusion in main analysis: original values → $\log_e$-transformation |

| Immune marker | Detection range specifications[a] | n | % | Handling strategy |
| --- | --- | --- | --- | --- |
| MIP1β | Detectable but not quantifiable range (LLOD ≤ value < LLOQ) | 1 | 0.26 | Exclusion from main analysis (inclusion in supplementary Bayesian analysis: QR-imputation) |
| MIP1β | Below the limit of detection (value < LLOD) | 1 | 0.26 | Exclusion from main analysis (inclusion in supplementary Bayesian analysis: QR-imputation) |
| PlGF | Within dynamic range (LLOQ ≤ value ≤ ULOQ) | 382 | 100.00 | Inclusion in main analysis: original values → $\log_e$-transformation |
| SAA | Within dynamic range (LLOQ ≤ value ≤ ULOQ) | 379 | 99.21 | Inclusion in main analysis: original values → $\log_e$-transformation |
| SAA | Detectable but not quantifiable range (LLOD ≤ value < LLOQ) | 1 | 0.26 | Exclusion from main analysis (inclusion in supplementary Bayesian analysis: QR-imputation) |
| SAA | Above quantifiable range (value > ULOQ) | 2 | 0.52 | Exclusion from main analysis (inclusion in supplementary Bayesian analysis: QR-imputation) |
| TARC | Within dynamic range (LLOQ ≤ value ≤ ULOQ) | 382 | 100.00 | Inclusion in main analysis: original values → $\log_e$-transformation |
| Tie2 | Within dynamic range (LLOQ ≤ value ≤ ULOQ) | 382 | 100.00 | Inclusion in main analysis: original values → $\log_e$-transformation |
| TNFα | Within dynamic range (LLOQ ≤ value ≤ ULOQ) | 382 | 100.00 | Inclusion in main analysis: original values → $\log_e$-transformation |
| TNFβ | Within dynamic range (LLOQ ≤ value ≤ ULOQ) | 181 | 47.38 | A-priori exclusion of this immune marker (<50% of values quantifiable) |
| TNFβ | Detectable but not quantifiable range (LLOD ≤ value < LLOQ) | 148 | 38.74 | |
| TNFβ | Below the limit of detection (value < LLOD) | 53 | 13.87 | |
| VCAM1 | Within dynamic range (LLOQ ≤ value ≤ ULOQ) | 382 | 100.00 | Inclusion in main analysis: original values → $\log_e$-transformation |
| VEGF | Within dynamic range (LLOQ ≤ value ≤ ULOQ) | 382 | 100.00 | Inclusion in main analysis: original values → $\log_e$-transformation |
| VEGFC | Within dynamic range (LLOQ ≤ value ≤ ULOQ) | 382 | 100.00 | Inclusion in main analysis: original values → $\log_e$-transformation |
| VEGFD | Within dynamic range (LLOQ ≤ value ≤ ULOQ) | 382 | 100.00 | Inclusion in main analysis: original values → $\log_e$-transformation |

**[a]The detection and quantification limits used in the present study were calculated separately from the standard curve of each assay run and therefore differ from the manufacturer’s published reference limits** (https://www.mesoscale.com/en/products/v-plex-human-biomarker-40-plex-kit-k15209d/).

*Abbreviations: bFGF, basic fibroblast growth factor; CRP, C-reactive protein; Flt1, fms-like tyrosine kinase 1 (VEGFR-1); GM-CSF, granulocyte-macrophage colony-stimulating factor; ICAM1, intercellular adhesion molecule 1; IFNγ, interferon gamma; IL1α, interleukin-1 alpha; IL1β, interleukin-1 beta; IL2, interleukin-2; IL4, interleukin-4;*

*IL5, interleukin-5; IL6, interleukin-6; IL7, interleukin-7; IL8, interleukin-8; IL10, interleukin-10; IL12/IL23p40, interleukin-12/interleukin-23 p40 subunit; IL12p70, interleukin-12 p70 subunit; IL13, interleukin-13; IL15, interleukin-15; IL16, interleukin-16; IL17A, interleukin-17A; IP10, interferon gamma-induced protein 10; LLOD, lower limit of detection; LLOQ, lower limit of quantification; MCP1, monocyte chemoattractant protein-1; MCP4, monocyte chemoattractant protein-4; MDC, macrophage-derived chemokine; MIP1α, macrophage inflammatory protein-1 alpha; MIP1β, macrophage inflammatory protein-1 beta; PlGF, placental growth factor; SAA, serum amyloid A; QR, quantile regression (imputation procedure); TARC, thymus and activation-regulated chemokine; Tie2, tyrosine kinase with immunoglobulin-like and EGF-like domains 2 (TEK receptor); TNFα, tumor necrosis factor alpha; TNFβ, tumor necrosis factor beta (lymphotoxin-alpha); ULOQ, upper limit of quantification; VCAM1, vascular cell adhesion molecule 1; VEGF, vascular endothelial growth factor A; VEGFC, vascular endothelial growth factor C; VEGFD, vascular endothelial growth factor D.*

Immune markers were included in the analyses if ≥50% of concentrations fell within the dynamic range; markers with <50% of values within the dynamic range were excluded a priori. The number of values within the respective range is reported as n (out of 382 total measurements).

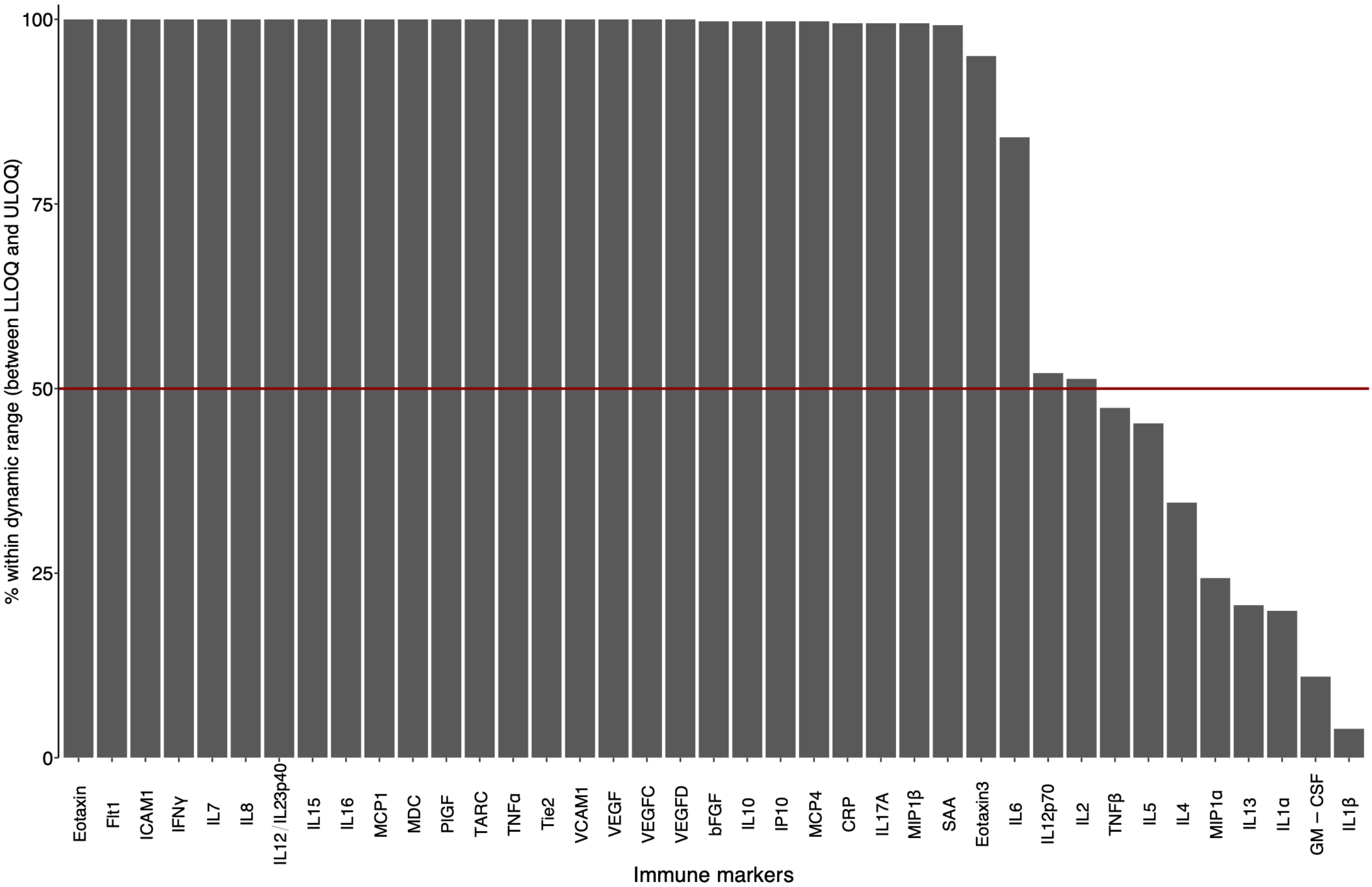


**Figure S1 (supplementing Table S1). Proportion of immune marker concentrations within the quantifiable (dynamic) range (lower limit of quantification ≤ value ≤ upper limit of quantification).**
The red horizontal line denotes the 50% threshold. Immune markers are ordered in descending order according to the proportion within the quantifiable range. Immune markers with <50% of values within the quantifiable range were excluded a priori (n=8/39).

### *SM 4 Volcano plot illustration of main LME model contrasts*

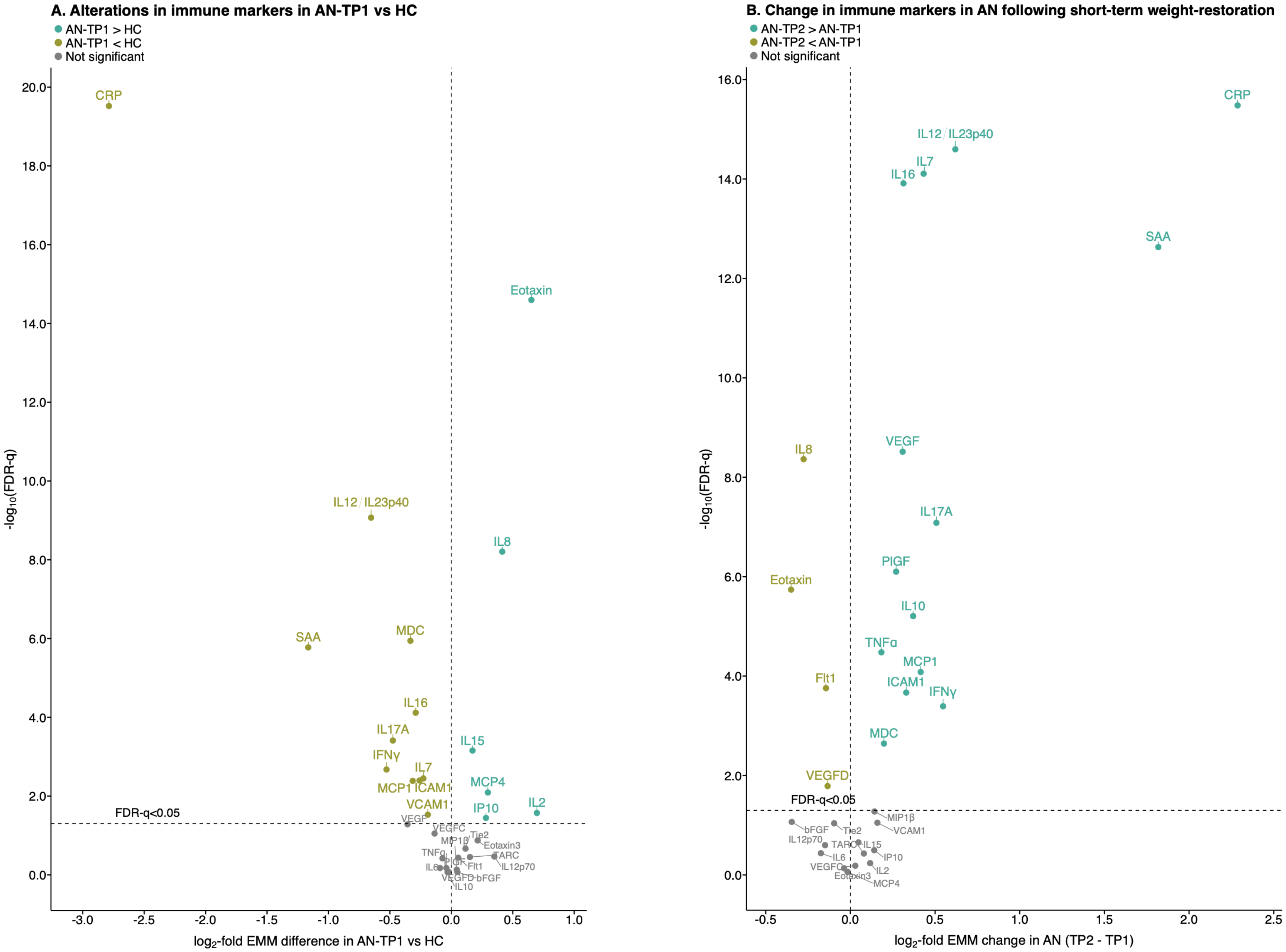

**Figure S2. Volcano plots illustrating the magnitude of cross-sectional and longitudinal differences in immune marker levels.**

*Abbreviations: EMM, estimated marginal mean; FDR-q, FDR-adjusted p-value.*

Statistics were derived from the main LME model, assessing group differences in immune marker levels (SM 2). The following contrasts are shown: AN-TP1 vs. HC (cross-sectional) and AN-TP2 vs. AN-TP1 (longitudinal). The x-axis represents the magnitude of group differences, expressed as the $\log_2$-fold change in estimated marginal means (from the main LME model). The y-axis shows the ($-\log_{10}$)-transformed FDR-adjusted p-values (FDR-q). Statistical significance was defined as FDR-q$<0.05$ (indicated by the dotted horizontal line). Immune markers are color-coded as follows: turquoise indicates AN-TP1$>$HC or AN-TP2$>$AN-TP1; khaki indicates AN-TP1$<$HC or AN-TP2$<$AN-TP1; grey indicates non-significant contrasts in the main analysis.

### *SM 5 Sensitivity analysis 1: adjustment for further covariates*

**Table S2. Demographic and clinical participant characteristics accounted for in sensitivity analysis 1.**

| **Demographic or clinical characteristic** | **Levels** | **Participants per study group** (yes or per level) |
| --- | --- | --- |
| Current smoking[a] | Yes/No | 0 AN-TP1<br>2 (2.44%) AN-TP2<br>13 (15.48%) RecAN<br>6 (5.56%) HC |
| Co-existing psychiatric conditions[b] | Yes/No | - Depression: 9 (8.33%) AN-TP1, 23 (27.38%) RecAN, 0 HC<br>- Anxiety: 6 (5.56%) AN-TP1, 5 (5.95%) RecAN, 0 HC<br>- OCD: 4 (3.70%) AN-TP1, 2 (2.38%) RecAN, 0 HC<br>- PTSD: 0 AN-TP1, 0 RecAN, 0 HC<br>- Addiction: 0 AN-TP1, 0 RecAN, 0 HC<br>- Somatization disorder: 1 (0.93%) AN-TP1, 0 RecAN, 0 HC |
| Co-existing somatic conditions | Yes/No | - Allergic rhinitis (current/within 2 weeks): 0 AN-TP1, 1 (1.22%) AN-TP2, 2 (2.38%) RecAN, 1 (0.93%) HC<br>- Cold-like symptoms (current/within 2 weeks): 3 (2.78%) AN-TP1, 7 (8.54%) AN-TP2, 4 (4.76%) RecAN, 7 (6.48%) HC<br>- Gingivitis (current/within 2 weeks): 0 AN-TP1, 0 AN-TP2, 0 RecAN, 1 (0.93%) HC<br><br>- Appendicitis (recent/>2 weeks ago): 1 (0.93%) AN-TP1, 0 AN-TP2, 1 (1.19%) RecAN, 0 HC<br>- Cystitis (recent/>2 weeks ago): 0 AN-TP1, 0 AN-TP2, 1 (1.19%) RecAN, 0 HC<br>- Gastroenteritis (recent/>2 weeks ago): 0 AN-TP1, 0 AN-TP2, 1 (1.19%) RecAN, 0 HC<br>- Pericarditis (recent/>2 weeks ago): 1 (0.93%) AN-TP1, 0 AN-TP2, 0 RecAN, 0 HC<br>- Tick bite (recent/>2 weeks ago): 0 AN-TP1, 0 AN-TP2, 1 (1.19%) RecAN, 0 HC<br><br>- Asthma (lifetime): 1 (0.93%) AN-TP1, 0 AN-TP2, 1 (1.19%) RecAN, 3 (2.78%) HC<br>- Borreliosis (lifetime): 1 (0.93%) AN-TP1, 0 AN-TP2, 0 RecAN, 1 (0.93%) HC<br>- Epidermolysis bullosa (lifetime): 1 (0.93%) AN-TP1, 0 AN-TP2, 0 RecAN, 0 HC<br>- Neurodermatitis (lifetime): 3 (2.78%) AN-TP1, 1 (1.22%) AN-TP2, 1 (1.19%) RecAN, 1 (0.93%) HC<br>- Polyallergy (lifetime): 1 (0.93%) AN-TP1, 0 AN-TP2, 1 (1.19%) RecAN, 1 (0.93%) HC |
| Contraception[c] | Yes/No | 12 (11.11%) AN-TP1<br>3 (3.66%) AN-TP2<br>51 (60.71%) RecAN<br>47 (43.52%) HC |
| Medication[d] | Yes/No | - Antibiotics: 0 AN-TP1, 0 AN-TP2, 1 (1.19%) RecAN, 1 (0.93%) HC<br>- Antihistamines: 1 (0.93%) AN-TP1, 3 (3.66%) AN-TP2, 2 (2.38%) RecAN, 2 (1.85%) HC<br>- Desensitization: 1 (0.93%) AN-TP1, 1 (1.22%) AN-TP2, 0 RecAN, 1 (0.93%) HC<br>- Glucocorticoid nasal spray: 1 (0.93%) AN-TP1, 1 (1.22%) AN-TP2, 1 (1.19%) RecAN, 1 (0.93%) HC<br><br>Psychoactive medication:<br>- SSRI: 3 (2.78%) AN-TP1, 2 (2.44%) AN-TP2, 8 (9.52%) RecAN, 0 HC<br>- Mirtazapine: 0 AN-TP1, 0 AN-TP2, 1 (1.19%) RecAN, 0 HC |

| **Demographic or clinical characteristic** | **Levels** | **Participants per study group** (yes or per level) |
| --- | --- | --- |
| Physical activity[e] | Level 0 | 19 (17.59%) AN-TP1, 13 (15.85%) AN-TP2, 16 (19.05%) RecAN, 19 (17.59%) HC |
| | Level 1 | 5 (4.63%) AN-TP1, 30 (36.59%) AN-TP2, 23 (27.38%) RecAN, 31 (28.70%) HC |
| | Level 2 | 21 (19.44%) AN-TP1, 18 (21.95%) AN-TP2, 35 (41.67%) RecAN, 47 (43.52%) HC |
| | Level 3 | 32 (29.63%) AN-TP1, 13 (15.85%) AN-TP2, 8 (9.52%) RecAN, 10 (9.26%) HC |
| | Level 4 | 31 (28.70%) AN-TP1, 8 (9.76%) AN-TP2, 2 (2.38%) RecAN, 1 (0.93%) HC |

*Abbreviations: OCD, obsessive-compulsive disorder; PTSD, post-traumatic stress disorder; SSRI, selective serotonin reuptake inhibitor.*

[a]Current smoking was defined as ≥1 cigarette per day.

[b]Lifetime (co-existing) psychiatric conditions were considered (assessed in AN-TP1, RecAN, and HC; not assessed in AN-TP2).

[c]Further characteristics on menstrual status: amenorrhea was present in 68 (62.96%) AN-TP1 and 46 (56.10%) AN-TP2; amenorrhea was not present in RecAN and HC; days since last menstrual period (Mean ± SD) in menstruating participants were 8.8 ± 13.9 days in AN-TP1, 10.0 ± 16.0 days in AN-TP2, 16.3 ± 10.7 days in RecAN, and 13.8 ± 8.8 days in HC.

[d]Medication intake during the two weeks preceding the study visit was considered.

[e]Physical activity was assessed with SIAB-EX[3], which contains a module that evaluates physical activity during the previous three months and classifies it into five levels of excessive activity (level 0, no excessive physical activity – level 4, very strong excessive activity [more than once per day or for prolonged periods, activity continues even despite physical weakness or pain]). Physical activity summary statistics per study group (Mean ± SD): AN-TP1 2.5 ± 1.4, AN-TP2 1.7 ± 1.2, RecAN 1.5 ± 1.0, HC 1.5 ± 0.9.

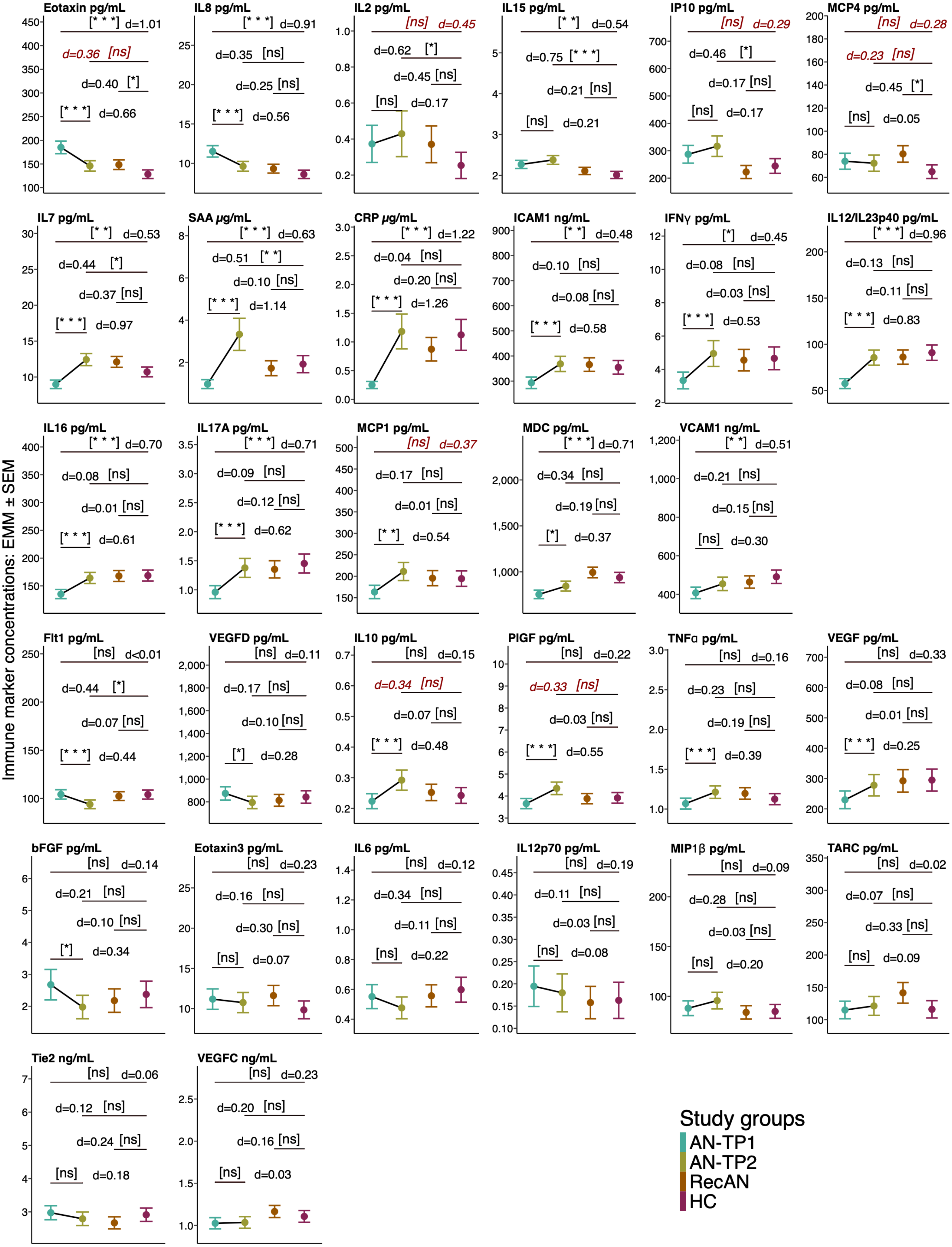

Immune marker concentrations: EMM ± SEM

Eotaxin pg/mL
450 400 350 300 250 200 150 100
[* * *] d=1.01
d=0.36 [ns]
d=0.40 [*]
[* * *] d=0.66

IL8 pg/mL
25 20 15 10
[* * *] d=0.91
d=0.35 [ns]
d=0.25 [ns]
[* * *] d=0.56

IL2 pg/mL
1.0 0.8 0.6 0.4 0.2
[ns] d=0.45
d=0.62 [*]
d=0.45 [ns]
[ns] d=0.17

IL15 pg/mL
5 4 3 2
[* *] d=0.54
d=0.75 [* * *]
d=0.21 [ns]
[ns] d=0.21

IP10 pg/mL
700 600 500 400 300 200
[ns] d=0.29
d=0.46 [*]
d=0.17 [ns]
[ns] d=0.17

MCP4 pg/mL
200 180 160 140 120 100 80 60
[ns] d=0.28
d=0.23 [ns]
d=0.45 [*]
[ns] d=0.05

IL7 pg/mL
30 25 20 15 10
[* *] d=0.53
d=0.44 [*]
d=0.37 [ns]
[* * *] d=0.97

SAA µg/mL
8 6 4 2
[* * *] d=0.63
d=0.51 [* *]
d=0.10 [ns]
[* * *] d=1.14

CRP µg/mL
3.0 2.5 2.0 1.5 1.0 0.5 0.0
[* * *] d=1.22
d=0.04 [ns]
d=0.20 [ns]
[* * *] d=1.26

ICAM1 ng/mL
900 800 700 600 500 400 300
[* *] d=0.48
d=0.10 [ns]
d=0.08 [ns]
[* * *] d=0.58

IFNγ pg/mL
12 10 8 6 4 2
[*] d=0.45
d=0.08 [ns]
d=0.03 [ns]
[* * *] d=0.53

IL12/IL23p40 pg/mL
200 150 100 50
[* * *] d=0.96
d=0.13 [ns]
d=0.11 [ns]
[* * *] d=0.83

IL16 pg/mL
400 350 300 250 200 150
[* * *] d=0.70
d=0.08 [ns]
d=0.01 [ns]
[* * *] d=0.61

IL17A pg/mL
3.5 3.0 2.5 2.0 1.5 1.0
[* * *] d=0.71
d=0.09 [ns]
d=0.12 [ns]
[* * *] d=0.62

MCP1 pg/mL
500 450 400 350 300 250 200 150
[ns] d=0.37
d=0.17 [ns]
d=0.01 [ns]
[* *] d=0.54

MDC pg/mL
2,000 1,500 1,000
[* * *] d=0.71
d=0.34 [ns]
d=0.19 [ns]
[*] d=0.37

VCAM1 ng/mL
1,200 1,000 800 600 400
[* *] d=0.51
d=0.21 [ns]
d=0.15 [ns]
[ns] d=0.30

Flt1 pg/mL
250 200 150 100
[ns] d<0.01
d=0.44 [*]
d=0.07 [ns]
[* * *] d=0.44

VEGFD pg/mL
2,000 1,800 1,600 1,400 1,200 1,000 800
[ns] d=0.11
d=0.17 [ns]
d=0.10 [ns]
[*] d=0.28

IL10 pg/mL
0.7 0.6 0.5 0.4 0.3 0.2
[ns] d=0.15
d=0.34 [ns]
d=0.07 [ns]
[* * *] d=0.48

PlGF pg/mL
10 9 8 7 6 5 4 3
[ns] d=0.22
d=0.33 [ns]
d=0.03 [ns]
[* * *] d=0.55

TNFα pg/mL
3.0 2.5 2.0 1.5 1.0
[ns] d=0.16
d=0.23 [ns]
d=0.19 [ns]
[* * *] d=0.39

VEGF pg/mL
700 600 500 400 300 200
[ns] d=0.33
d=0.08 [ns]
d=0.01 [ns]
[* * *] d=0.25

bFGF pg/mL
6 5 4 3 2
[ns] d=0.14
d=0.21 [ns]
d=0.10 [ns]
[*] d=0.34

Eotaxin3 pg/mL
25 20 15 10
[ns] d=0.23
d=0.16 [ns]
d=0.30 [ns]
[ns] d=0.07

IL6 pg/mL
1.4 1.2 1.0 0.8 0.6 0.4
[ns] d=0.12
d=0.34 [ns]
d=0.11 [ns]
[ns] d=0.22

IL12p70 pg/mL
0.45 0.40 0.35 0.30 0.25 0.20 0.15 0.10
[ns] d=0.19
d=0.11 [ns]
d=0.03 [ns]
[ns] d=0.08

MIP1β pg/mL
200 150 100
[ns] d=0.09
d=0.28 [ns]
d=0.03 [ns]
[ns] d=0.20

TARC pg/mL
350 300 250 200 150 100
[ns] d=0.02
d=0.07 [ns]
d=0.33 [ns]
[ns] d=0.09

Tie2 ng/mL
7 6 5 4 3
[ns] d=0.06
d=0.12 [ns]
d=0.24 [ns]
[ns] d=0.18

VEGFC ng/mL
2.5 2.0 1.5 1.0
[ns] d=0.23
d=0.20 [ns]
d=0.16 [ns]
[ns] d=0.03

Study groups
AN-TP1
AN-TP2
RecAN
HC

**Figure S3. Line plots illustrating differences in immune marker levels according to sensitivity analysis 1 (adjusted for additional covariates).**

*Abbreviation: SEM, standard error of the mean.*

Statistics were derived from the supplementary LME model adjusted for additional covariates, including current smoking, co-existing psychiatric and somatic conditions, contraceptive use, other medications including psychoactive medications, and physical activity (SM 2, Table S2). Points represent estimated marginal means per study group (color-coded) and immune marker, with error bars indicating standard errors of the mean (original scale; marker concentrations $\log_e$-transformed for analysis). Study time points TP1 and TP2 in AN (longitudinal change) are connected by a black line. FDR-adjusted significance (FDR across all contrasts and all immune markers) and effect size estimate Cohen’s d are presented for contrasts. Significance levels: [***], FDR-q$<0.001$; [**], FDR-q$<0.01$; [*], FDR-q$<0.05$; [ns], nonsignificant. Red-colored significance/effect size labels denote contrasts that were significant in the main analysis but not in sensitivity analysis 1 (i.e., after additional covariate adjustment).

### ***SM 6 Sensitivity analysis 2: Bayesian LME models***

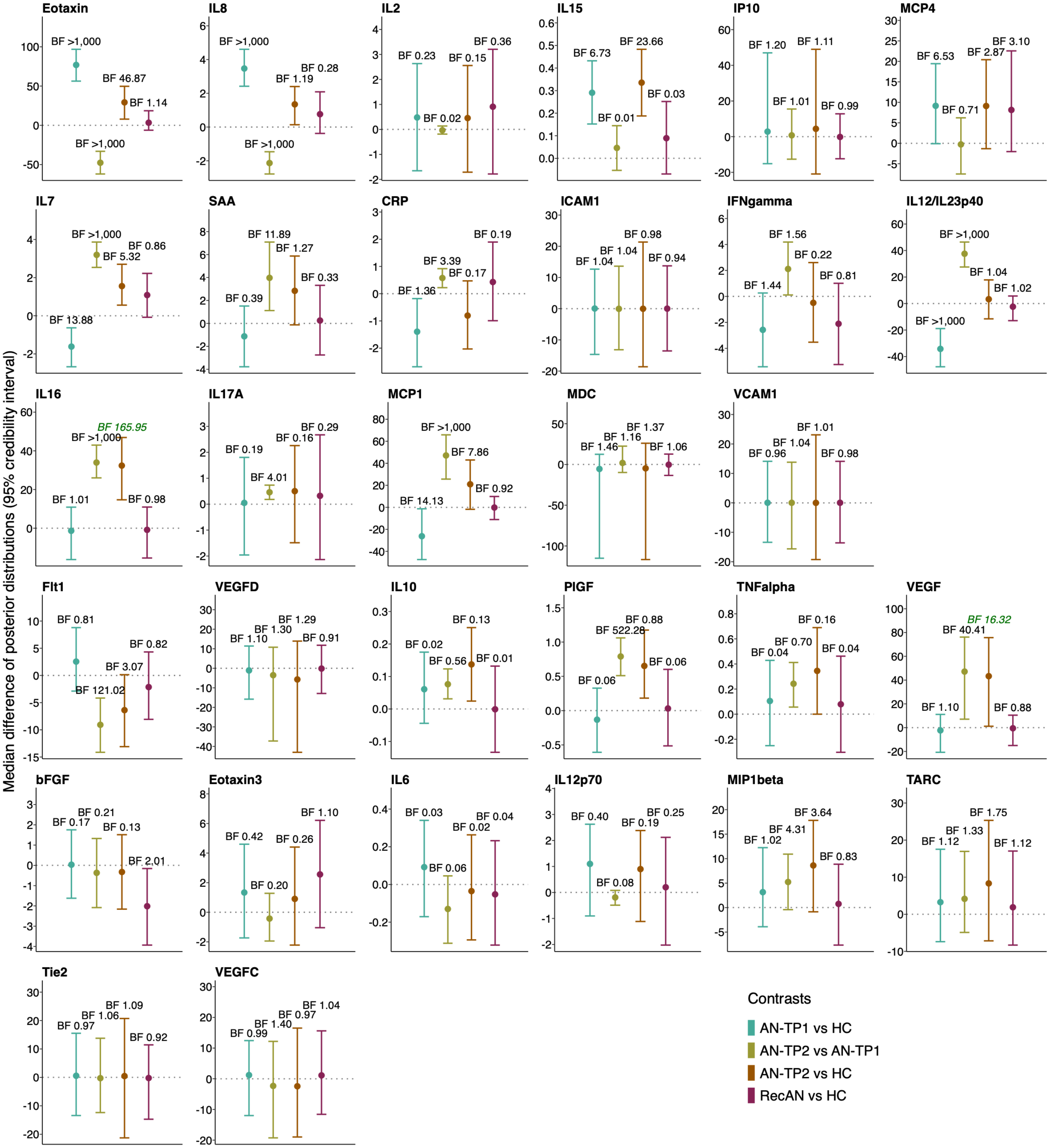

**Figure S4. Line plots illustrating Bayesian LME model-derived contrasts in immune marker levels (sensitivity analysis 2).**

*Abbreviation: $BF_{(10)}$, Bayes Factor in favor of the alternative hypothesis.*

Statistics were derived from the supplementary Bayesian LME model, representing a more inclusive approach that incorporates immune marker concentrations within the quantifiable range as well as values imputed using the QRILC-initialized bounded iterative procedure below and above the quantifiable range. Points represent the median group differences of the posterior distributions (color-coded) for each immune marker, with error bars indicating 95% credible intervals. Bayes Factors ($BF_{10}$) in favor of the alternative hypothesis (H1) are reported. BF benchmarks are defined as follows: BF>30, very strong evidence in favor of H1; BF>10, strong evidence in favor of H1; BF>3, moderate evidence in favor of H1; BF>1, weak evidence in favor of H1; BF<1/3, moderate evidence against H1 and in favor of the null hypothesis (H0). Green-colored BFs denote contrasts that were nonsignificant in the main analysis; however, the more inclusive Bayesian approach indicated strong evidence (BFs >10) in favor of group differences.

### *SM 7 Follow-up analysis: clinical associations*

**Table S3. Associations between immune marker levels and clinical variables.**

| Immune marker | Clinical variable | $\boldsymbol{\beta}$ | se | t | p | q | d |
|---|---|---|---|---|---|---|---|
| *Only nominally significant (p<0.05) associations are presented.*<br>*FDR-multiple testing correction was applied across all tested immune markers per clinical variable.* | | | | | | | |
| **(A) GLMs in AN-TP1**<br>• Tested immune markers (significant contrast AN-TP1 vs. HC in the main LME model; SM 2, Figure 1): CRP, Eotaxin, ICAM1, IFNγ, IL2, IL7, IL8, IL12/IL23p40, IL15, IL16, IL17A, IP10, MCP1, MCP4, MDC, SAA, VCAM1<br>• Tested clinical variables: AN-subtype, DOI, BMI-SDS, leptin, EDI-2 core score, BDI-II total score | | | | | | | |
| Eotaxin | BMI-SDS | -0.09 | 0.03 | -2.59 | 0.011 | 0.062 | 0.51 |
| ***IL8*** | | -0.10 | 0.03 | -3.62 | <0.001 | ***0.006*** | 0.71 |
| ***IL12/IL23p40*** | | 0.16 | 0.04 | 3.50 | <0.001 | ***0.006*** | 0.69 |
| ICAM1 | Leptin | 0.09 | 0.04 | 2.24 | 0.027 | 0.066 | 0.44 |
| IFNγ | | 0.11 | 0.05 | 2.36 | 0.020 | 0.066 | 0.47 |
| ***IL12/IL23p40*** | | 0.10 | 0.03 | 2.98 | 0.004 | ***0.031*** | 0.59 |
| ***IL17A*** | | 0.13 | 0.04 | 3.30 | 0.001 | ***0.023*** | 0.66 |
| IP10 | | 0.10 | 0.04 | 2.28 | 0.025 | 0.066 | 0.45 |
| MDC | | 0.05 | 0.02 | 2.39 | 0.019 | 0.066 | 0.47 |
| VCAM1 | | 0.09 | 0.04 | 2.40 | 0.018 | 0.066 | 0.48 |
| IFNγ | EDI-2 core score | 0.02 | 0.01 | 2.05 | 0.043 | 0.726 | 0.40 |
| **(B) Longitudinal LME models for AN-TP2 vs. AN-TP1**<br>• Tested immune markers (significant contrast AN-TP2 vs. AN-TP1 in the main LME model; SM 2, Figure 1): CRP, Eotaxin, Flt1, ICAM1, IFNγ, IL7, IL8, IL10, IL12/IL23p40, IL16, IL17A, MCP1, MDC, PlGF, SAA, TNFα, VEGF, VEGFD<br>• Tested clinical variables: Δleptin, ΔEDI-2 core score, ΔBDI-II total score | | | | | | | |
| IFNγ | ΔLeptin | 0.17 | 0.06 | 2.80 | 0.006 | 0.051 | 0.41 |
| ***IL12/IL23p40*** | | 0.09 | 0.03 | 3.27 | 0.001 | ***0.026*** | 0.65 |
| **(C) GLMs in RecAN**<br>• Tested immune marker (significant contrast RecAN vs. HC in the main LME model; SM 2, Figure 1): MCP4<br>• Tested clinical variables: DOR, BMI-SDS, leptin, EDI-2 core score, BDI-II total score | | | | | | | |
| *No nominally significant (p<0.05) associations* | | | | | | | |

*Abbreviations: DOI, duration of illness; DOR, duration of recovery.*

Associations between immune marker levels (only significant contrasts according to the main LME model) and clinical variables were examined using GLMs in AN-TP1 and RecAN, and LME models for AN-TP2 vs. AN-TP1 (including all study groups but focusing on the longitudinal AN contrast, adjusted for the amount of weight gain via ΔBMI-SDS; see SM 2 for model specifications). Only nominally significant associations ($p<0.05$) are shown; associations that remained significant after FDR-adjustment across all tested immune markers per clinical variable are highlighted in ***bold-italics***. Model statistics include the unstandardized coefficient ($\boldsymbol{\beta}$), its standard error (se), t-value, unadjusted p-value (two-tailed), FDR-q, and Cohen’s d.

3. Fichter, Quadflieg. *Strukturiertes Inventar Für Anorektische Und Bulimische Eßstörungen Nach DSM-IV Und ICD-10 (SIAB)*. 1st ed. Hogrefe; 1999.
